# Alveolar hemoglobin and localized lung inflammation define a mortality continuum in post-HCT pulmonary hemorrhage

**DOI:** 10.64898/2026.12.29.26371526

**Authors:** Geoffrey Cheng, Jessica Mu, Adrian M. Baris, Madeline Y. Mayday, Gustavo Reyes, Hanna Kim, Lauren M. Strecker, Danielle O. Weise, Stefanie N. Sveiven, Melissa A. Gabriel, Courtney M. Rowan, Jeffery J. Auletta, Paul L. Martin, Kamar Godder, Christine N. Duncan, Erin M. Kreml, Janet R. Hume, Hisham Abdel-Azim, Jennifer A. McArthur, Amy K. Keating, Geoffrey D.E. Cuvelier, Muna Qayed, Rabi Hanna, Kris Mahadeo, Troy C. Quigg, Julie C. Fitzgerald, James S. Killinger, Michelle P. Hudspeth, Paul Castillo, Heidi M. Mansour, Timothy J. Griffin, Christine H. Wendt, Jaap J. Boelens, Caroline A. Lindemans, Samuel B. Goldfarb, Stella M. Davies, Christopher C. Dvorak, Matt S. Zinter, the Pediatric Transplant and Cell Therapy Consortium (PTCTC) and TRANSPIRE network Investigators

## Abstract

**Background:** Pulmonary hemorrhage after hematopoietic cell transplantation (HCT) results in 50-75% mortality despite current treatment strategies. The pathobiology is presumed related to endothelial injury and inflammation but detailed human studies are sparse.

**Methods:** We enrolled 253 HCT patients at 32 children’s hospitals who underwent 322 BAL procedures (2014-2025) and measured BAL hemoglobin, markers of hemolysis and heme metabolism, cytokines, and bulk transcriptomes. Data were correlated with each other and clinical outcomes. Results were compared to paired blood samples and validated using BALs from the TRANSPIRE study (n=65) and from Princess Máxima Hospital in Utrecht, the Netherlands (n=32).

**Results:** Pulmonary bleeding was identified visually in 82/322 BALs and was tightly correlated with BAL Hgb (ρ=0.759, p<0.001). Both deeper red color and higher BAL Hgb were associated with progressively higher mortality and longer mechanical ventilation (p<0.001). BAL Hgb was associated with BAL bilirubin, free iron, hemopexin, heme oxygenase-1, and ferritin and relative decreases in heme- and iron-scavenging capacity. BAL Hgb was strongly correlated with a BAL cytokine axis reflecting stromal chemokines and IL6 (ρ=0.552, p<0.001) but was not strongly associated with plasma cytokines. BAL cytokine elevation explained about half the association between BAL Hgb and mortality. Relationships between BAL Hgb and key cytokines were validated in the TRANSPIRE and Utrecht cohorts. Finally, as BAL Hgb increased, BAL transcriptomes showed increased pathways related to heme metabolism, alveolar epithelium, and extracellular matrix structure, whereas pathways related to alveolar macrophages and antigen presentation were increased the least.

**Conclusions:** Post-HCT pulmonary hemorrhage exists on a continuum defined by significant lung burden of hemolytic products, decrease in heme-metabolism capacity, upregulation of lung stromal chemokine axis, and gene expression signatures indicating epithelial injury and repair. Future studies are needed to determine which of these axes can be affected to improve the survivability of this post-HCT complication.

**KEY POINTS:**

- Post-HCT pulmonary hemorrhage leads to increased hemoglobin breakdown products and reduced scavenging capacity in the alveolus
- Post-HCT pulmonary hemorrhage is linked to alveolar inflammation defined by stromal chemokines and IL6

## INTRODUCTION

Up to 20% of pediatric hematopoietic cell transplantation (HCT) patients require intensive care for a range of organ toxicities and infections.^1–4^ One of the most severe post-HCT complications is pulmonary hemorrhage, which can be anatomically regionalized due to infection or vascular erosion, or can be diffuse in nature (diffuse alveolar hemorrhage, DAH).^5,6^ DAH is diagnosed in the presence of hypoxia and radiographic infiltrates when serial bronchoalveolar lavage (BAL) reveals progressive hemoconcentration and/or cytology shows >20% hemosiderin-laden macrophages.^7–10^ However, clinical instability may preclude bronchoscopy and often results in a presumptive diagnosis. DAH occurs in 2-5% of HCTs, is present in 7-10% of post-HCT ICU admissions, and is associated with 50-75% mortality.^6,11–20^

The pathobiology of post-HCT DAH is likely multifactorial.^21,22^ In one proposed model, direct endothelial insults from an underlying systemic disease (thrombotic microangiopathy, graft-versus-host disease, infection) or toxic exposure (chemotherapy, radiation) cause loss of endothelial cell-cell junctions, glycocalyx shedding, platelet activation, microthrombosis, and immune cell recruitment, activation, and transmigration.^5–7,10^ Together these disrupt the alveolar-capillary membrane resulting in a microvascular bleed. Subsequently, cell-free heme and iron propagate reactive oxygen species and cellular damage, creating a cycle of pulmonary injury.^23–29^ Though these mechanisms are commonly cited, there are no animal models for post-HCT DAH and investigable human biosamples remain sparse.

Based on the proposed mechanisms, DAH treatment typically includes empiric antimicrobials, transfusion support, high-dose corticosteroids, and mechanical ventilation. The efficacy of high-dose corticosteroids remains unclear; some retrospective cohorts show benefit and some suggest harm, and no prospective trials exist.^30–32^ Intravenous and/or nebulized anti-fibrinolytics and/or activated clotting factors have been variably associated with improved clinical outcomes.^30,33–35^ Persistently high mortality despite these therapies suggests there are additional targets these treatments don’t address.^30,31,36–38^ Therefore, we evaluated paired BAL and blood samples from HCT patients with a range of pulmonary hemorrhage severity based on BAL color and hemoglobin levels. We used transcriptomic and protein assays to comprehensively investigate drivers of DAH and identify possible therapeutic targets.

## METHODS

### Patients

As previously described, from 2014-2025, HCT recipients at 32 children’s hospitals in the United States, Canada, and Australia were prospectively screened for clinically-indicated BAL procedures. Under local IRB approval, patients/guardians consented to BAL biobanking and, in a subset, blood collection. Clinical care including microbiologic testing, antimicrobial treatment, and immunomodulation was not standardized and was performed per the discretion of the treating physician. In addition, we enrolled non-HCT patients with either no significant medical history or only chronic stable conditions (e.g. epilepsy, bronchomalacia) undergoing bronchoscopy at UCSF Benioff Children’s Hospital between 2022-2025. All controls were at baseline health and had negative BAL microbiology. Healthy controls were not included in statistical analyses but their data are displayed alongside HCT patients to contextualize HCT values.

### Samples

Excess BAL was aliquoted and cryopreserved on dry ice immediately after bronchoscopy. Whole blood was collected at the time of bronchoscopy or within 1 hour and aliquoted into EDTA and PAXgene tubes; EDTA tubes underwent centrifugation and separation of plasma. All samples were stored at -70°C until processing.

### Clinical Data

Demographics, underlying disease, HCT characteristics, illness severity, comorbidities, blood and BAL cell counts, and microbiology results were collected on all patients. Outcomes data were collected through hospital discharge.

### Laboratory Data

BAL hue was assessed on first thaw by classifying samples according to clear, yellow, and red 1 (lightest) through red 6 (darkest). BAL Hgb was measured in unfractionated BAL (Sigma MAK115). Intracellular Hgb was estimated using BAL RBC count and an average MCH of 30 pg/celL; extracellular Hgb was estimated as total less intracellular. BAL total protein was assessed using Pierce BCA method (ThermoFisher A55864); with BAL protein_non-Hgb_ equal to the assay value minus Hgb. Hemolysis by-products were assessed using total 2^+^,3^+^ unbound iron (ThermoFisher EEA009) and bilirubin (MyBioSource MBS8305392). Hemolysis scavenging proteins and metabolism enzymes and were assessed using haptoglobin, hemopexin, ferritin, and heme oxyengase-1 (HMOX-1, MesoScale Discovery). BAL and plasma cytokines were assessed with a Luminex 96-plex assay (MilliporeSigma Milliplex HD48A/B, Eve Technologies). BAL and whole blood gene expression were generated using previously described protocols (Zymo, New England Biolabs).^39–42^

### Analysis

Count and continuous variables were summarized using numbers and percentages or medians and interquartile ranges (IQR), as appropriate. Outcomes were analyzed using the most recent sample from each patient using the Kaplan-Meier function and Cox proportional hazards models or cumulative incidence function with competing risks regression.^43–45^ Relationships between BAL Hgb and categorical or continuous variables were described using Wilcoxon-rank sum tests and Spearman non-parametric correlation coefficients, respectively. Relationships between BAL Hgb, cytokines, and mortality were tested using logistic regression models with interaction terms and difference-in-marginal-effects analyses.^46,47^ Relationships between BAL Hgb and gene expression were tested using negative binomial models with repeat samples addressed using patients as mixed effects (*limma, voom, dream, variancePartition*).^48^

We analyzed gene expression according to (1) relative (fractional) gene expression using within-sample scaling to sequencing depth and (2) quantitative (absolute) gene expression using external spike-ins to approximate absolute RNA mass.^49–51^ Differentially expressed genes were summarized at the pathway level using MSigDB Hallmark, Reactome, and Gene Ontology databases with self-contained and competitive gene set testing (*fry, cameraPR*).^52^ BAL and blood cell fractions were imputed using CIBERSORTx and reference single cell atlases from *Sikkema et al* and *Jin et al*.^53–55^ All analyses involving more than 10 comparisons used Benjamini-Hochberg adjusted p-values to address multiple hypothesis testing. Details are available in the **Supplemental Materials.**

## RESULTS

### Patients

We collected 322 BALs from 253 HCT patients at 32 children’s hospitals between 2014-2025 (**Figure 1A**). Patient characteristics, underlying disease, and transplant strategies varied across the cohort (**Table 1**). BAL occurred at a median of 116 days post-HCT (IQR 36-352) at which point respiratory symptoms had been present for a median of 8 days (IQR 2-22, **Table 2**). Many patients had poor immune function at enrollment, as evidenced by nearly 50% incidence of GVHD and a median blood ALC of 0.41 x10^3^cells/uL (IQR 0.17-1.03). Intensive care was required in >50% of cases, and 31% of patients died or required ≥7 days of mechanical ventilation (**Table 3**). Characteristics of the 32 non-HCT controls are included in **Table S3**.

**Figure 1.**
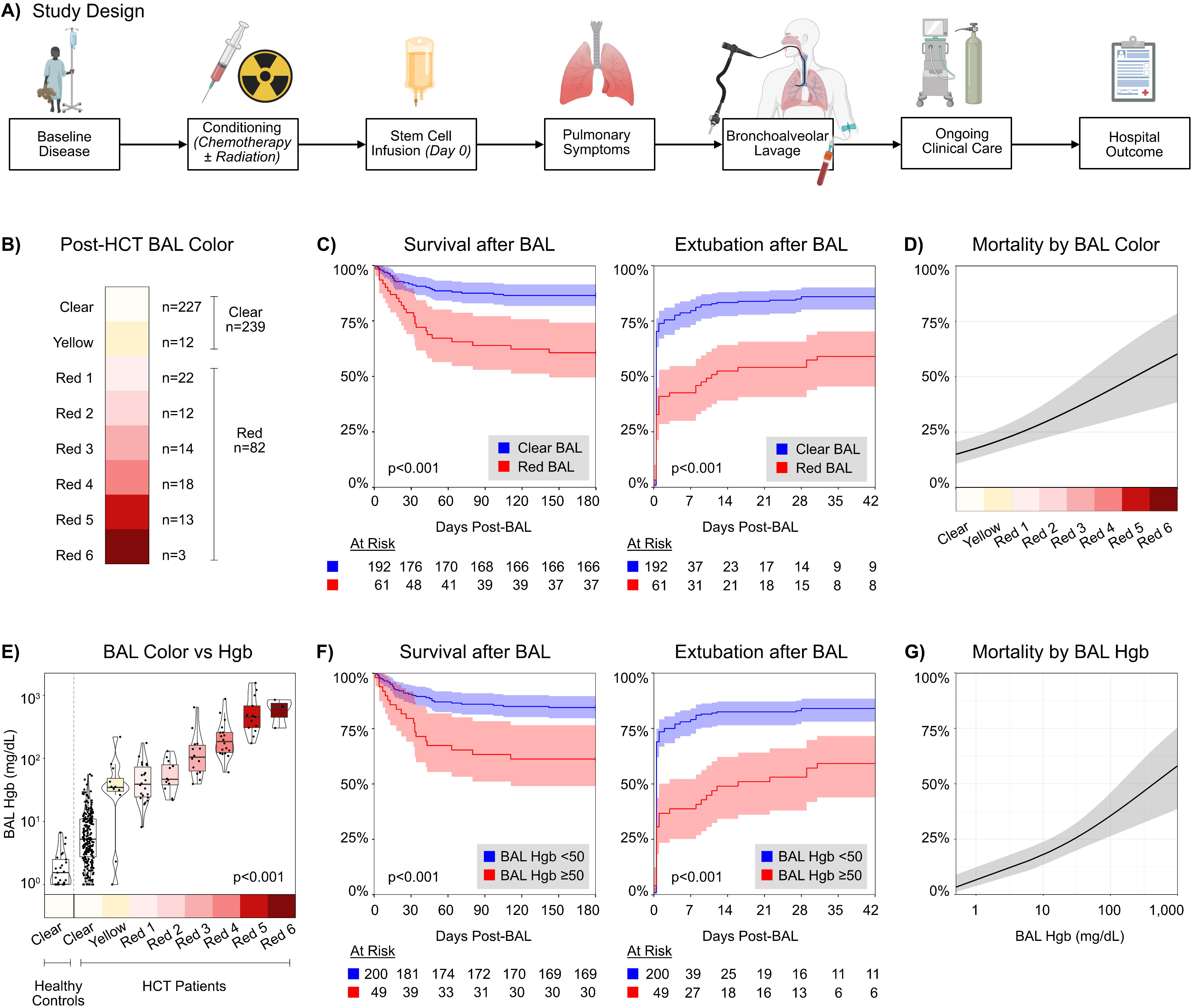
**Legend**: (A) Study design. 253 pediatric patients received conditioning chemotherapy followed by HCT followed by ≥1 BAL for evaluation of pulmonary symptoms. All patients were followed through hospital discharge with no loss to follow-up. **(B) BAL color.** BAL color was assessed on the 1st thaw according to a nominal scale and summarized as clear (n=239) or red (n=82). **(C) Outcomes by BAL color.** The most recent sample from each patient was used for outcomes analyses. Differences in survival from the time of BAL through hospital discharge or day +180 were plotted according to BAL color and assessed with the log-rank test. Differences in the cumulative incidence of extubation (alive) from the time of BAL through hospital discharge or day +42 were plotted according to BAL color and assessed with the competing risks regression function. **(D) BAL color-outcome continuum.** In-hospital mortality was assessed across shades of BAL using logistic regression with color as an ordered variable. **(E) BAL color and BAL Hgb.** BAL Hgb is plotted according to BAL color and association between variables in HCT patients only is testing using Spearman correlation. **(F) Outcomes by BAL Hgb.** The BAL Hgb cutoff of 50 mg/dL was selected as the optimal cutoff for 180-day survival analysis using the maximally select rank/log-rank statistic (*maxstat*). Differences in survival from the time of BAL through hospital discharge or day +180 were plotted according to BAL Hgb and assessed with the log-rank test. Differences in the cumulative incidence of extubation (alive) from the time of BAL through hospital discharge or day +42 were plotted according to BAL color and assessed with the competing risks regression function. **(G) BAL Hgb-outcome continuum.** In-hospital mortality was assessed across BAL Hgb levels using logistic regression. Abbreviations: BAL (bronchoalveolar lavage), HCT (hematopoietic cell transplantation), Hgb (hemoglobin).

**Table 1.** Clinical Characteristics of Enrolled Patients **Legend:** Count variables are listed as number with percentage. Continuous variables are listed as median with IQR. Ethnicity unknown for n=9. HCT Source and Donor type for allogeneic only. One donor type missing. *Conditioning agents: alkylating agents included busulfan, cyclophosphamide, melphalan, thiotepa, treosulfan. Anti-metabolite agents included clofarabine, cytarabine, fludarabine. Serotherapy agents included anti-thymocyte globulin (ATG) and alemtuzumab.

| **Per-Patient Characteristics** | **Overall<br>N = 253** | **Clear BAL<br>N = 192** | **Blood-Tinged BAL<br>N = 61** | **Sig.** |
|---|---|---|---|---|
| **Age** (years) | 11.2 (4.8-17.1) | 11.5 (5.2-17.4) | 10.6 (4.2-15.6) | p=0.137 |
| **Sex** |  |  |  | p=0.187 |
| Female | 102 (40%) | 73 (38%) | 29 (48%) |  |
| Male | 151 (60%) | 119 (62%) | 32 (52%) |  |
| **Ethnicity** |  |  |  | p=0.110 |
| Hispanic or Latino | 68 (27%) | 47 (24%) | 21 (34%) |  |
| Not Hispanic or Latino | 176 (70%) | 139 (72%) | 37 (61%) |  |
| **Race** |  |  |  | p=0.927 |
| Asian | 27 (11%) | 20 (10%) | 7 (11%) |  |
| Black | 29 (11%) | 22 (11%) | 7 (11%) |  |
| Multi-Racial | 36 (14%) | 28 (15%) | 8 (13%) |  |
| Native American | 3 (1.2%) | 3 (1.6%) | 0 (0%) |  |
| Pacific Islander | 2 (0.8%) | 2 (1.0%) | 0 (0%) |  |
| Unknown | 10 (4.0%) | 7 (3.6%) | 3 (4.9%) |  |
| White | 146 (58%) | 110 (57%) | 36 (59%) |  |
| **Region** |  |  |  | p=0.634 |
| USA/Atlantic | 27 (11%) | 21 (11%) | 6 (9.8%) |  |
| USA/Midwest | 34 (13%) | 24 (13%) | 10 (16%) |  |
| USA/Northeast | 20 (7.9%) | 15 (7.8%) | 5 (8.2%) |  |
| USA/South | 14 (5.5%) | 8 (4.2%) | 6 (9.8%) |  |
| USA/Southwest | 13 (5.1%) | 11 (5.7%) | 2 (3.3%) |  |
| USA/West | 117 (46%) | 89 (46%) | 28 (46%) |  |
| Australia | 23 (9.1%) | 20 (10%) | 3 (4.9%) |  |
| Canada | 5 (2.0%) | 4 (2.1%) | 1 (1.6%) |  |
| **Disease** |  |  |  | p=0.265 |
| Aplastic Anemia | 17 (6.7%) | 12 (6.3%) | 5 (8.2%) |  |
| Hemoglobinopathy | 11 (4.3%) | 9 (4.7%) | 2 (3.3%) |  |
| Histiocytic/HLH | 7 (2.8%) | 5 (2.6%) | 2 (3.3%) |  |
| Leukemia | 137 (54%) | 112 (58%) | 25 (41%) |  |
| Lymphoma | 12 (4.7%) | 8 (4.2%) | 4 (6.6%) |  |
| Metabolic | 12 (4.7%) | 7 (3.6%) | 5 (8.2%) |  |
| Multiple | 1 (0.4%) | 0 (0%) | 1 (1.6%) |  |
| Other | 5 (2.0%) | 3 (1.6%) | 2 (3.3%) |  |
| Primary immunodeficiency | 35 (14%) | 26 (14%) | 9 (15%) |  |
| Solid Tumor | 16 (6.3%) | 10 (5.2%) | 6 (9.8%) |  |
| **HCT Type** |  |  |  | p=0.175 |
| Allogeneic | 234 (92%) | 180 (94%) | 54 (89%) |  |
| Autologous | 19 (7.5%) | 12 (6.3%) | 7 (11%) |  |
| **HCT Source** |  |  |  | p=0.147 |
| Bone marrow | 97 (41%) | 77 (43%) | 20 (37%) |  |
| Cord blood | 33 (14%) | 21 (12%) | 12 (22%) |  |
| Peripheral blood | 104 (44%) | 82 (46%) | 22 (41%) |  |
| **HCT Donor** |  |  |  | p=0.820 |
| Matched related | 47 (20%) | 36 (20%) | 11 (20%) |  |
| Matched unrelated | 51 (22%) | 37 (21%) | 14 (26%) |  |
| Mismatched related | 70 (30%) | 56 (31%) | 14 (26%) |  |
| Mismatched unrelated | 65 (28%) | 50 (28%) | 15 (28%) |  |
| **Conditioning Regimen\*** |  |  |  |  |
| Alkylating agent | 183 (72%) | 140 (73%) | 43 (70%) | p=0.488 |
| Anti-metabolite agent | 138 (55%) | 105 (55%) | 33 (54%) | p=0.936 |
| Serotherapy | 101 (40%) | 76 (40%) | 25 (41%) | p=0.846 |
| Total body irradiation (TBI) | 75 (30%) | 57 (30%) | 18 (30%) | p=0.982 |

**Table 2.** Characteristics for each BAL **Legend:** Count variables are listed as number with percentage. Continuous variables are listed as median with IQR. GVHD unknown for n=28. TMA evaluable for UCSF subjects only (n=128). Metagenomic sequencing results unavailable for n=8.

| **Per-BAL Characteristics** | **Overall<br>N = 322** | **Clear BAL<br>N = 240** | **Blood-Tinged BAL<br>N = 82** | **Sig.** |
|---|---|---|---|---|
| **Age at BAL** (years) | 10.9 (4.8-16.9) | 11.1 (5.2-17.4) | 10.0 (3.8-15.2) | p=0.030 |
| **Time post-HCT** (days) | 116 (36-352) | 143 (38-434) | 63 (33-191) | p=0.004 |
| **Days from respiratory symptoms to BAL** | 8 (222) | 8 (3,24) | 9 (2,27) | p=0.471 |
| **Comorbidities** |  |  |  |  |
| GVHD at time of BAL | 97 (33%) | 71 (32%) | 26 (38%) | p=0.344 |
| GVHD ever prior to BAL | 146 (50%) | 112 (50%) | 34 (49%) | p=0.942 |
| TMA prior to BAL | 30 (23%) | 9 (10%) | 21 (53%) | p<0.001 |
| **Pre-BAL Respiratory Support** |  |  |  | p<0.001 |
| No oxygen | 178 (55%) | 154 (64%) | 24 (29%) |  |
| Nasal oxygen or NIV | 82 (25%) | 53 (22%) | 29 (35%) |  |
| Mechanical ventilation | 62 (19%) | 33 (14%) | 29 (35%) |  |
| **Blood Lab Values** |  |  |  |  |
| WBC (x10<sup>3</sup>/uL) | 4.40 (2.50-8.30) | 4.50 (2.50-8.40) | 4.30 (2.60-7.50) | p=0.658 |
| ANC (x10<sup>3</sup>/uL) | 3.04 (1.66-5.28) | 3.04 (1.66-5.20) | 2.98 (1.72-5.65) | p=0.900 |
| ALC (x10<sup>3</sup>/uL) | 0.41 (0.17-1.03) | 0.43 (0.18-1.13) | 0.36 (0.12-0.75) | p=0.119 |
| BUN (mg/dL) | 15 (10-24) | 13 (9-20) | 24 (13-40) | p<0.001 |
| eGFR (mL/min/1.73m<sup>2</sup>) | 110.1 (78.0-149.1) | 115.1 (83.5-151.7) | 94.9 (60.0-139.0) | p=0.011 |
| **BAL Lab Values** |  |  |  |  |
| Red blood cells (x10<sup>3</sup>/uL) | 0.36 (0.05-1.90) | 0.16 (0.02-0.57) | 11.53 (3.00-47.25) | p<0.001 |
| Total nucleated cells (x10<sup>3</sup>/uL) | 0.30 (0.14-1.13) | 0.29 (0.12-1.06) | 0.34 (0.16-1.13) | p=0.469 |
| Neutrophils (cells/uL) | 49.3 (9.0-501) | 49.7 (7.5-500) | 44.0 (26.3-512) | p=0.622 |
| Monocytes/Macrophages (cells/uL) | 135 (61.0-267) | 107 (49.5-265) | 153 (88.9-319) | p=0.285 |
| Lymphocytes (cells/uL) | 13.5 (4.4-56.0) | 12.5 (3.5-48.5) | 14.3 (8.6-57.0) | p=0.394 |
| Basophils (cells/uL) | 0.0 (0.0-0.0) | 0.0 (0.0-0.0) | 0.0 (0.0-0.0) | p=0.392 |
| Eosinophils (cells/uL) | 0.0 (0.0-6.0) | 0.0 (0.0-7.4) | 0.0 (0.0-3.9) | p=0.604 |
| **BAL Microbiology Results** |  |  |  |  |
| Any pathogen | 153 (48%) | 117 (49%) | 36 (44%) | p=0.448 |
| Bacteria | 73 (23%) | 63 (26%) | 10 (12%) | p=0.009 |
| Virus | 93 (29%) | 66 (28%) | 27 (33%) | p=0.349 |
| Eukaryote | 44 (14%) | 32 (13%) | 12 (15%) | p=0.767 |
| **BAL Metagenomic Seq.** |  |  |  |  |
| Any pathogen | 183 (58%) | 138 (59%) | 45 (56%) | p=0.564 |
| Bacteria | 109 (35%) | 89 (38%) | 20 (25%) | p=0.028 |
| Virus | 113 (36%) | 80 (34%) | 33 (41%) | p=0.301 |
| Eukaryote | 18 (5.7%) | 14 (6.0%) | 4 (4.9%) | p=0.999 |

**Table 3.** Patient Outcomes **Legend:** Count variables are listed as number with percentage. Continuous variables are listed as median with IQR.

| **Per-Patient Outcomes** | **Overall<br>N = 253** | **Clear BAL<br>N = 192** | **Blood-Tinged BAL<br>N = 61** | **Significance** |
|---|---|---|---|---|
| **Need for Intensive Care** | 135 (53%) | 85 (44%) | 50 (82%) | p<0.001 |
| **Mechanical Ventilation ≥7 days after BAL** | 58 (23%) | 31 (16%) | 27 (44%) | p<0.001 |
| **In-Hospital Death** | 52 (21%) | 27 (14%) | 25 (41%) | p<0.001 |
| **Death or ≥7 days Ventilation after BAL** | 79 (31%) | 44 (23%) | 35 (57%) | p<0.001 |

### Clinical Assessment of Pulmonary Hemorrhage

82/322 post-HCT BALs from 61/253 patients were red-tinged (**Figure 1B**). Compared to HCT patients with clear BAL, these patients were younger, earlier post-HCT, more likely to have TMA, had worse renal function, more commonly required supplement oxygen prior to BAL, and had higher quantities of BAL RBC (p<0.05, **Tables 1-2**). In addition, patients with red-tinged BAL were more likely to require intensive care, had higher mortality, and had longer time from BAL to extubation (p<0.001, **Figure 1C**, **Table 3**). Logistic regression identified a progressive increase in mortality as BAL color progressed to darker shades of red (**Figure 1D**). To test whether patient characteristics differed by red intensity, we split red BALs into light red (Red 1-3) and dark red (Red 4-6); those with dark red BAL had comparable clinical characteristics but non-survivors died faster and survivors had longer time from BAL to extubation (p<0.05, **Tables S4-6**, **Figure S1A**).

### BAL Hemoglobin

BAL color assessment is subjective and could be affected by lighting, oxidation, clotting, non-Hgb pigments, and other factors. Therefore, to better quantify bleeding we measured BAL Hgb directly and confirmed a close correlation with BAL color scale (Spearman ρ=0.759, p<0.001, **Figure 1E**). A median 86% of Hb was estimated to be extracellular (IQR 68%–97%), which was slightly lower in red samples than clear samples (67%, IQR 31–79% vs. 92%, IQR 80–98%, respectively; p<0.001). Re-analysis of clinical factors by BAL Hgb identified subtle associations not seen when analyzing by BAL color, including modest relationships between BAL Hgb and (1) BAL total nucleated cell count, (2) BAL neutrophil count, and (3) BAL monocyte/macrophage count (Spearman ρ=0.23-0.31, p<0.05). Cox regression identified a mortality HR=1.47 (95% CI 1.01-2.15, p=0.044) for each log_10_ increase in BAL Hgb, independent of age, sex, ANC, ALC, days post-HCT, and pre-BAL respiratory support. Maximally selected log-rank statistics identified a BAL Hgb cutoff of 56 mg/dL (multiplicity-corrected p=0.002), which we rounded to 50 mg/dL; this cutoff was associated with both mortality and time to extubation (p<0.001, **Figure 1F**). We identified a second Hgb cutoff of 10 mg/dL; relative to those with BAL Hgb 10-50 mg/dL, those with BAL Hgb ≥50 mg/dL had greater mortality and survivors had longer time from BAL to extubation (**Figure S1B**). However, logistic regression confirmed a progressive increase in mortality as BAL Hgb increased (p<0.001, **Figure 1G**), suggesting an overall continuum in bleeding-related mortality risk.

### Hemolysis and Heme Metabolism

To better understand the sequelae of bleeding in the alveolar space, we next measured hemolysis break-down products, binding proteins, and key metabolic enzymes. Although the Hgb scavenger protein haptoglobin did not increase with increasing BAL Hgb (p=0.675), the heme scavenger protein hemopexin, the heme catabolism enzyme HMOX-1, the heme breakdown products bilirubin and total unbound iron, and the iron-binding protein ferritin all increased with increasing BAL Hgb (p<0.05, **Figure 2A, Data File 1**). However, total BAL protein_non-Hgb_ increased significantly with increasing BAL Hgb (Spearman ρ=0.541, p<0.001, **Figure S2**), so to account for an overall protein leak during hemorrhage, we next normalized these hemolysis markers to BAL Hgb. Here we found that the ratios of BAL haptoglobin/Hgb, hemopexin/Hgb, and HMOX-1/Hgb all decreased with increasing BAL Hgb, indicating decreased scavenger and catabolic availability (p<0.001, **Figure 2B**). Similarly, the ratio of BAL ferritin to total iron decreased with increasing levels of BAL Hgb (p<0.001), indicating decreased free iron binding capacity at higher BAL Hgb levels.

**Figure 2.**
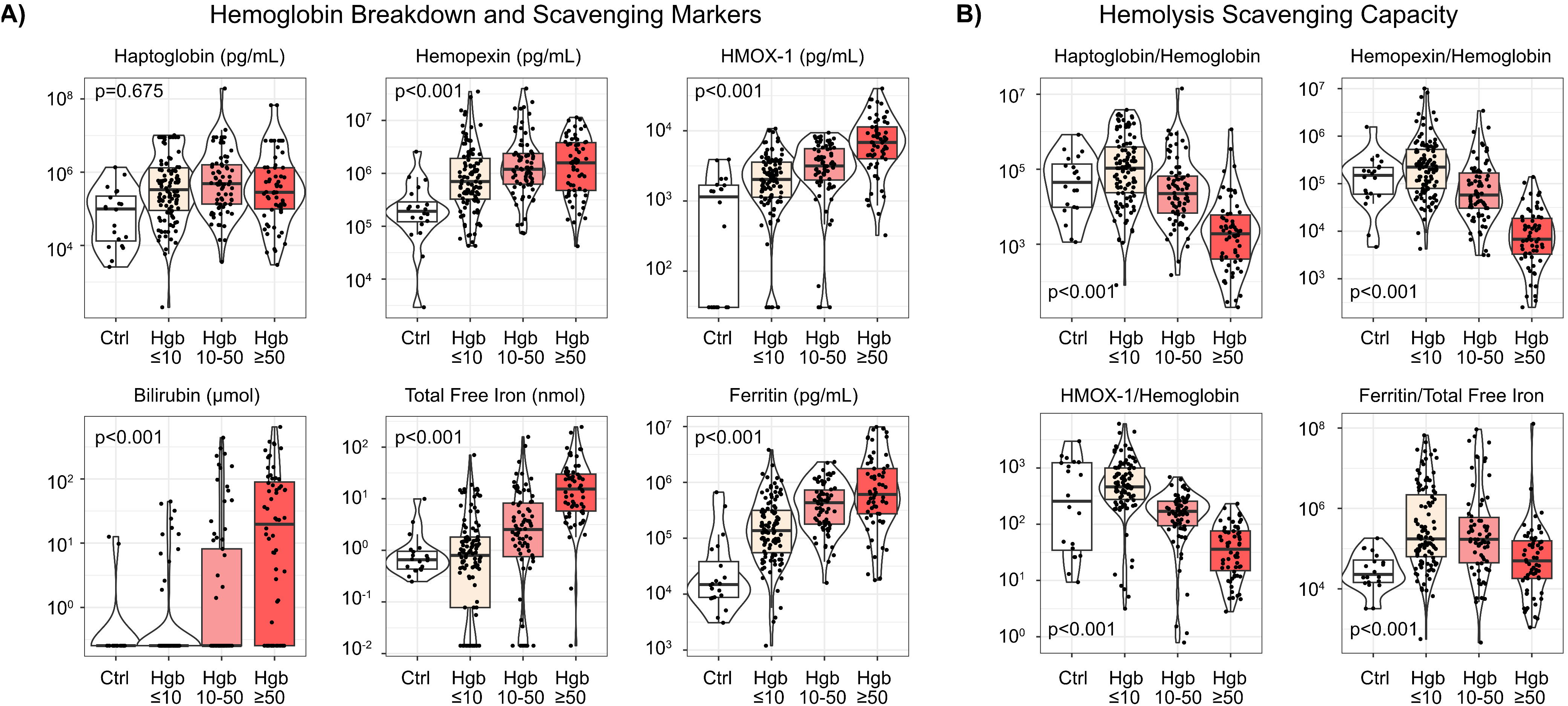
**Legend: (A) Hemoglobin breakdown and scavenging markers.** Analytes measured in n=242/322 HCT BALs. Correlations between BAL Hgb and haptoglobin, hemopexin, HMOX-1, Bilirubin, total free (unbound) iron, and ferritin were tested using Spearman correlation. For visualization, patient values are grouped according to clinically significant BAL Hgb cutoffs, with healthy pediatric controls plotted for reference. **(B) Hemolysis scavening capacity.** Correlations between BAL Hgb and the haptoglobin/hemoglobin, hemopexin/hemoglobin, HMOX-1/hemoglobin, and ferritin, bilirubin, total free iron/ferritin ratios were tested using Spearman correlation. Values in healthy pediatric controls are plotted for reference. Abbreviations: Ctrl (healthy control), Hgb (hemoglobin), HMOX-1 (heme oxygenase-1).

### Pulmonary and Systemic Inflammation

Cell-free hemoglobin, heme, and iron are potent oxidants and pro-inflammatory mediators.^24,56,57^ Therefore, to better explore the role of inflammation in post-HCT DAH, we measured and compared cytokine levels in both BAL and plasma, hypothesizing that cytokine enrichment in BAL relative to plasma would provide evidence of compartmentalized immune activation.

First, given the multi-collinearity of cytokine biology, we reduced 82 BAL cytokines to 3 core latent factors that together explained nearly 50% of the cytokine variance in the cohort (**Data File 2**). Factor 1 was characterized by stromal-derived chemokines and trophic factors (e.g. CCL1, CXCL12, IL6, CCL13); factor 2 was characterized by IL1/TNF-driven inflammation (e.g. IL1B, CSF1, TNF, CXCL8); and factor 3 was characterized by NK/T-cell cytotoxic activation markers (eg: GZMA, FASLG, PRF1, CXCL9, **Figure 3A**). Factor 1 showed the strongest correlation with BAL Hgb (Spearman ρ=0.552, p<0.001), whereas factors 2 and 3 showed positive but weaker associations (**Figure 3B**).

**Figure 3.**
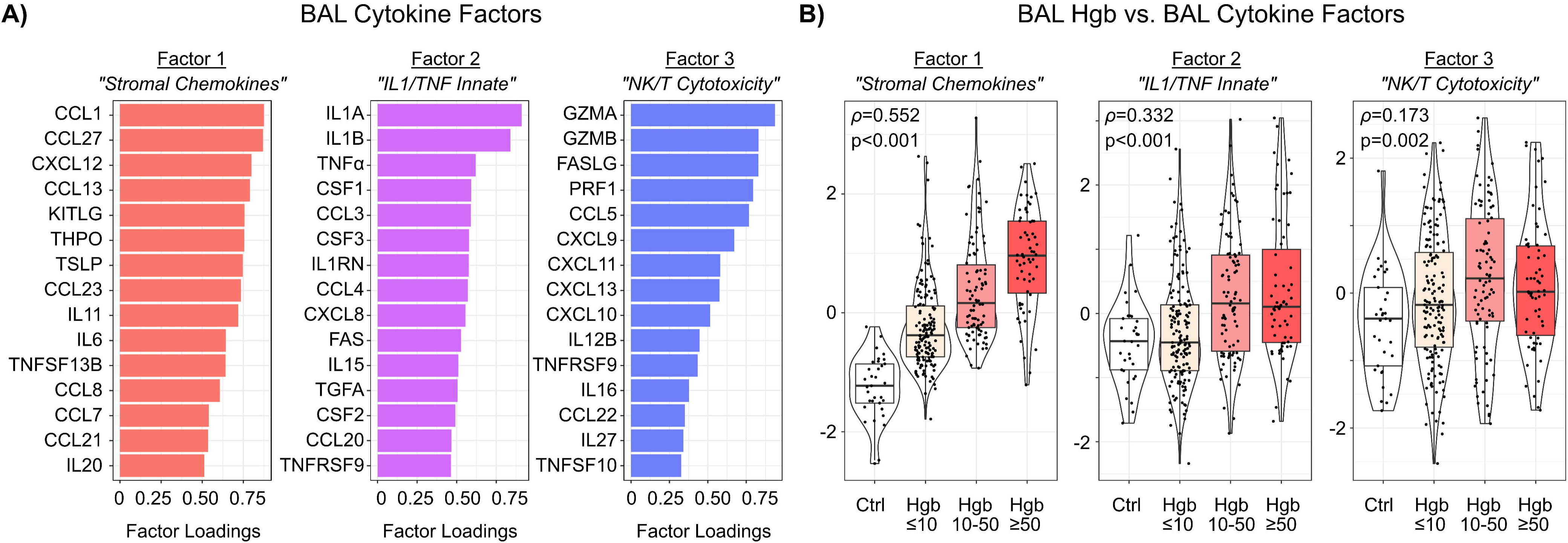
**Legend: (A) BAL cytokine factors.** Cytokines available for n=310/322 HCT BALs. Latent factor analysis was used reduce log_10_-transformed values of 82 BAL cytokines to 3 latent factors with oblique rotation using the minimum residual extraction method (*psych*). Cytokines most correlated with each latent factor were determined by regression coefficient with the top 15 for each factor displayed. For disambiguity, cytokines are listed by their gene name. **(B) BAL Hgb vs. BAL cytokine factors.** BAL values for each latent factor were determined using the regression method and correlated with BAL Hgb using the Spearman correlation test. Values and the haptoglobin/hemoglobin, hemopexin/hemoglobin, HMOX-1/hemoglobin, and ferritin, bilirubin, total free iron/ferritin ratios were tested using Spearman correlation. For visualization, patient values are grouped according to clinically significant BAL Hgb cutoffs, with healthy pediatric controls shown for reference. Abbreviations: Ctrl (healthy control), Hgb (hemoglobin).

When analyzing individual cytokines, 71 of 82 markers increased in BAL with increasing BAL Hgb (p_adj_<0.05), with top correlated markers including TNFSF13B, CCL1, CCL2, CCL7, CCL8, CCL13, IL6, IL10, IL20, and CXCL12 (**Figure 4A, Data Files 3-5**). In contrast, only 21 of 82 markers increased in plasma with increasing BAL Hgb, with generally much smaller correlation coefficients (p_adj_<0.05, **Figure 4A)**. Since BAL cytokines could rise in DAH simply due to admixture of cytokine-rich blood with alveolar edema fluid, we next tested whether BAL-to-plasma cytokine ratios changed with degree of alveolar bleeding. BAL-to-plasma ratios increased with increasing BAL Hgb for 59 cytokines (p_adj_<0.05, **Figure 4A**). As BAL Hgb increased, cytokines that increased more in BAL than in plasma again included TNFSF13B, CCL1, CCL2, CCL7, CCL8, CCL13, IL6, IL10, and CXCL12 (**Figure 4B**).

**Figure 4.**
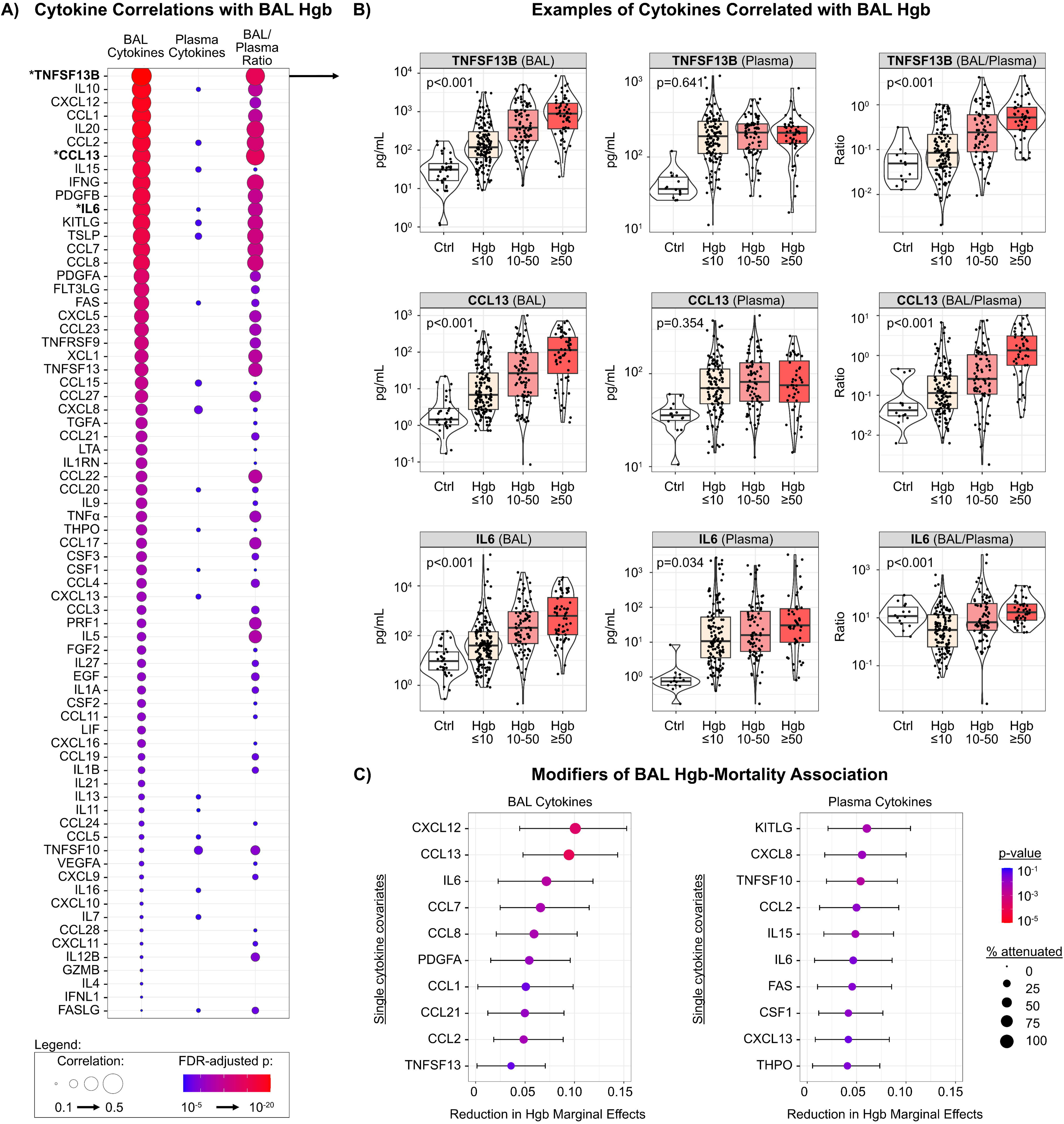
**Legend: (A) Cytokines correlated with BAL Hgb.** BAL Hgb was tested for correlation with BAL cytokines (left), plasma cytokines (middle), and BAL/plasma cytokine ratios (right) using Spearman correlation with FDR-adjustment of p-values. Cytokines are listed in descending order from highest to lowest BAL correlation with BAL Hgb. For disambiguity, cytokines are listed by their gene name. **(B) Examples of cytokines correlated with BAL Hgb.** BAL values (left), plasma values (middle), and BAL/plasma ratios (right) are listed for TNFSF13B (top), CCL13 (middle), and IL6 (bottom). Correlations with BAL Hgb were tested using Spearman correlation. For visualization, patient values are grouped according to clinically significant BAL Hgb cutoffs, with healthy pediatric controls shown for reference. **(C) Modifiers of BAL Hgb-Mortality Association.** A difference in marginal effects analysis was conducted, where associations between BAL Hgb and mortality were tested in logistic regression models with and without each cytokine (left). Reduction in the association betwee BAL Hgb and mortality due to each cytokine is shown in absolute terms and percentage of total attenuation, with 95% confidence interval determined by 2000 bootstraps. This analysis was repeated for BAL cytokines (left) and plasma cytokines (right). Abbreviations: Ctrl (healthy control), Hgb (hemoglobin).

To test whether BAL Hgb remained associated with clinical outcomes independent of measurable alveolar inflammation, we fit a Cox proportional hazards model adjusting for BAL cytokine factors 1, 2, and 3 as well as age, sex, and days post-HCT; BAL Hgb remained associated with mortality (aHR 1.56 per log_10_ increase in BAL Hgb, 95% CI 1.02-2.40, p=0.043).

To test whether the relationship between BAL Hgb and clinical outcomes could be explained in part by alveolar inflammation, we used three statistical approaches. ***First***, we tested for modification of the association between BAL Hgb and mortality according to cytokine level using interaction terms. There were no significant interaction terms for cytokine factors 1-3 (p>0.05) nor for individual cytokines (p_adj_>0.05, **Data File 6**), indicating the incline of the Hgb-mortality curve did not steepen or flatten at different cytokine levels. ***Second***, we tested for modification of the association between BAL Hgb and mortality in nested regression models adding cytokine values as a covariate (difference-in-average-marginal-effects analysis). The association between Hgb and mortality was reduced after accounting for cytokine factor 1 but not other factors. Specifically, each log_10_ increase in BAL Hgb conferred a 16.2% increase in the average predicted probability of death, which attenuated to 7.3% after adjustment for factor 1 (95% bootstrap percentile CI 3.0–14.2; 2000 resamples), corresponding to 55% attenuation. In exploratory analyses, 15 BAL cytokines attenuated the association between BAL Hgb and mortality within 95% confidence intervals, all consistent with cytokines contributing to factor 1 (**Figure 4C, Data Files 7-8**). Several plasma cytokines also attenuated the association between BAL Hgb and mortality but to a lesser extent. **Third,** we estimated the Hgb-mortality curve according to tertiles of key cytokines identified above. Examples of the association between BAL Hgb and mortality at different levels of key cytokines are shown in **Figure 5A**. A Venn diagram of BAL cytokines that were (1) associated with BAL Hgb, (2) concentrate in the BAL more than the plasma, and (3) partially modify (attenuate) the relationship between BAL Hgb and mortality identified 12 cytokines with the strongest evidence for biological relevance to post-HCT pulmonary hemorrhage (**Figure 5B**). Similar analysis for plasma biomarkers yielded no strong candidates.

**Figure 5.**
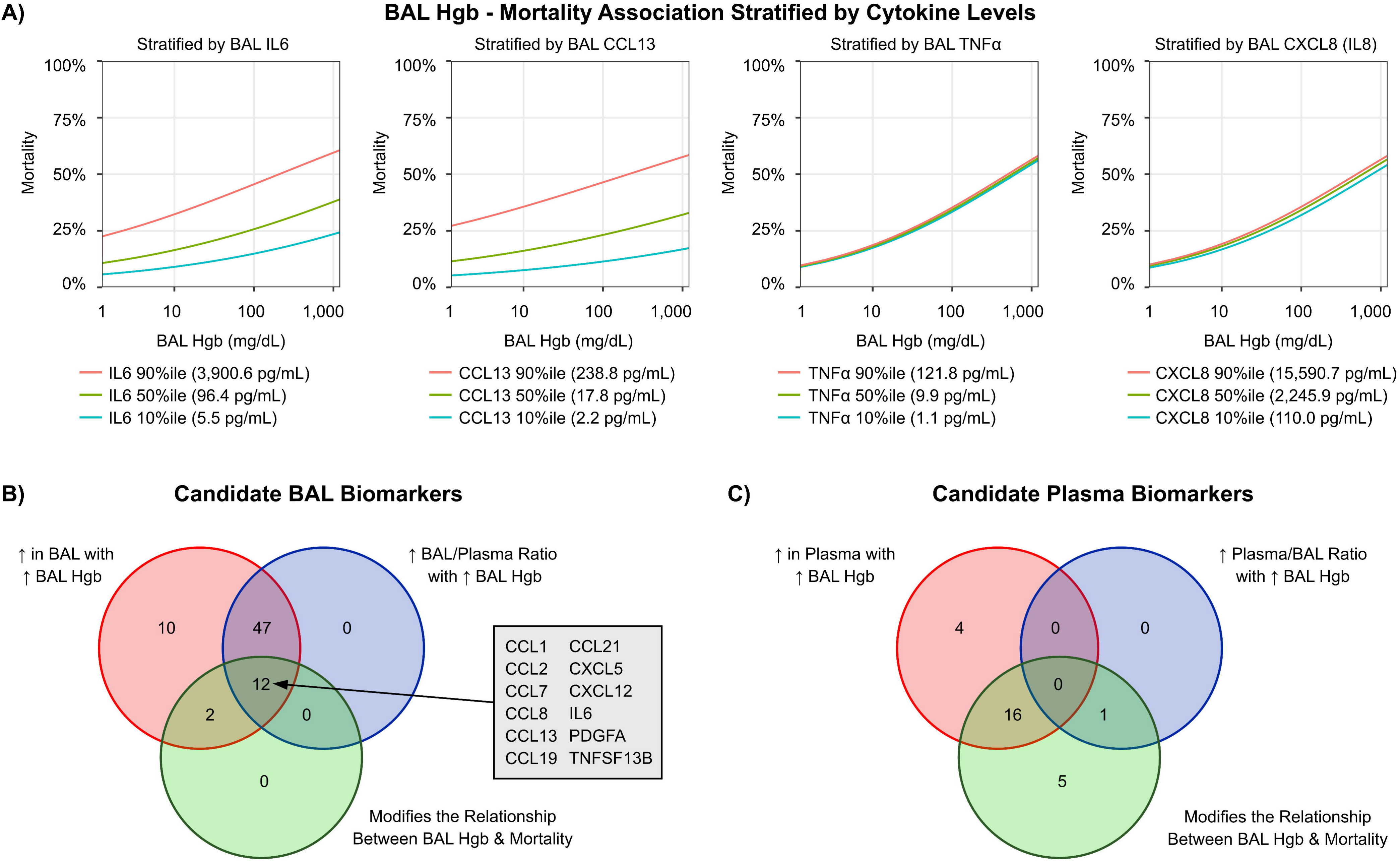
**Legend: (A) Stratification of the BAL Hgb-mortality relationship according to BAL cytokine levels.** Logistic regression models for mortality predicted by BAL log_10_(Hgb) were fit with inclusion of a single cytokine covariate (e.g. BAL IL6). Marginal effects were calculated across the range of observed Hgb levels for cytokine levels at the 10th, 50th, and 90th percentile of observed values in the cohort and the Hgb-mortality estimates were plotted fixed at each of the 3 cytokine levels. IL6 and CCL13 are selected to show stratification of Hgb-mortality curves; TNF and CXCL8 are selected as examples of cytokines that do not impact the Hgb-mortality curve. **(B) Candidate BAL biomarkers.** A Venn diagram shows BAL cytokines that increase with increasing BAL Hgb (red circle), that concentrate in BAL more than plasma with increasing BAL Hgb (blue circle), and that modifiy (partially attenuate) the association between BAL Hgb and mortality (green circle). 12 cytokines met all 3 conditions, implying biological importance to post-HCT pulmonary hemorrhage. **(C) Candidate plasma biomarkers.** No cytokines met all 3 criteria when measured in the blood. Abbreviations: Ctrl (healthy control), Hgb (hemoglobin).

### Pulmonary and Systemic Gene Expression

To further expand on biological pathways associated with pulmonary hemorrhage, we next analyzed BAL gene expression levels as a function of BAL Hgb. To best model the data, we analyzed both relative (fractional) gene expression and quantitative (absolute) gene expression. As a fraction of total gene expression, 4,432 genes were associated with BAL Hgb (p_adj_<0.05, **Figure 6A**); pathway analysis indicated a relative increase in heme metabolism and extracellular matrix remodeling and a relative decrease in antigen presentation and interferon signaling (p_adj_<0.05, **Data Files 9-10**). When considering absolute gene expression, BAL Hgb was positive correlated with BAL RNA quantity (Spearman ρ=0.19, p<0.001), and nearly all genes increased nominally with increasing BAL Hgb (n=17,490/18,288 genes, p_adj_<0.05, **Figure 6A**), consistent with a global increase in RNA transcripts in the BAL fluid (median log_2_FC=0.93 per log_10_ increase in Hgb). Pathway analysis identified an absolute increase in heme metabolism and extracellular matrix remodeling, whereas antigen presentation pathways were increased the least or in some cases not at all (**Figure 6B**, **Data Files 11-12**). We then used cell type deconvolution to estimate BAL cell fractions based on bulk transcriptomes, scaled these cell fractions to total BAL RNA quantity, and tested for correlations with BAL Hgb. The majority of alveolar and conducting airways epithelial cells increased transcription with increasing BAL Hgb, as did many lymphoid and myeloid cell types, with the notable exception of alveolar macrophages and dendritic cells, which showed a negative relationship with BAL Hgb (**Figure 6C**, **Data File 13**).

**Figure 6.**
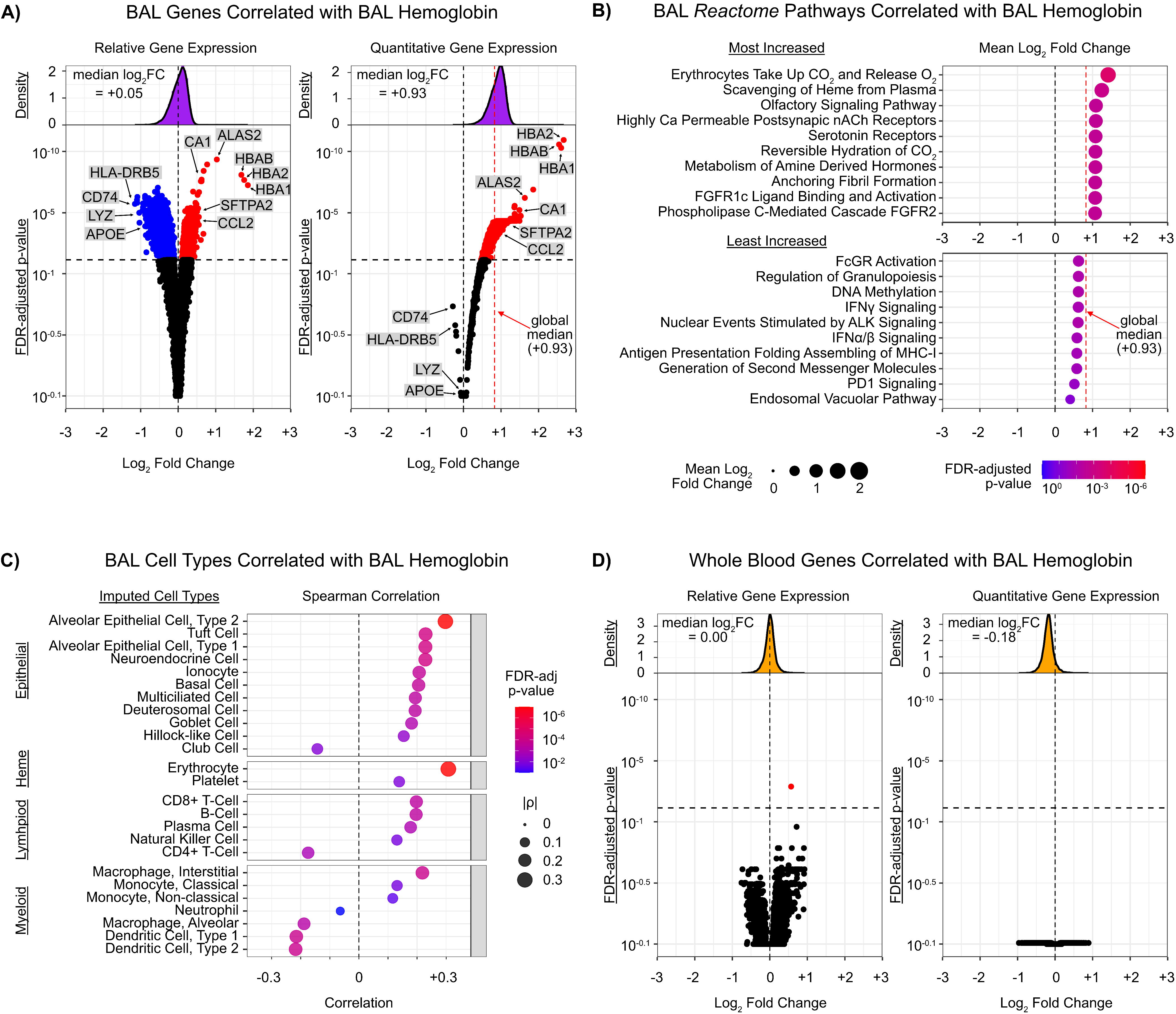
**Legend: (A) BAL gene expression correlated with BAL Hgb.** BAL gene expression available for n=318/322 HCT BALs. Differentially expressed genes were estimated first using sequencing depth normalization to yield relative gene expression (left), with global log_2_FC effects (per log_10_(Hgb) in BAL) centered around zero (*limma, voom, dream*). DEGs were then estimated using ERCC spike-in size scaling to yield quantitative gene expression (right), with global log_2_FC effects centered around +0.93, indicating a global increase in transcript abundance as BAL Hgb increased. **(B) BAL gene expression pathways correlated with BAL Hgb.** To account for the global increase in transcript abundance associated with increasing BAL Hgb, self-contained gene set analysis was performed using the Reactome gene set repository (*fry*). Gene sets that were most and least increased are displayed with dotted red line indicating the global median log2FC shift associated with BAL Hgb. **(C) BAL cell types correlated with BAL Hgb.** Cell type deconvolution was performed using *Sikkema et al* and *Jin et al* lung and blood single cell reference atlases (*CIBERSORTx*). Cell fractions underwent quantiative scaling using ERCC spike-ins and were tested for association with BAL Hgb using Spearman correlations. **(D) Whole blood gene expression correlated with BAL Hgb.** Whole blood gene expression available for n=223/322 HCT BALs. Differential gene expression testing was performed using transcriptomes from PAXgene tubes collected at the time of BAL, using methodology analagous to part A. No major changes in blood transcriptomes were detected in association with changing BAL Hgb. Abbreviations: Ctrl (healthy control), Hgb (hemoglobin).

Paired whole blood transcriptomes were available for 223/322 BALs and only 1/15,825 genes was associated with BAL Hgb (**Figure 6D**, **Data File 14-15**). Whole blood RNA quantity was not associated with BAL Hgb (Spearman ρ=-0.06, p=0.476), and no genes changed in absolute expression in the blood with increasing BAL Hgb. Gene set enrichment analysis of the full ranked gene list identified modest coordinated shift towards pathways such as neutrophil-mediated immunity, Hallmark Hypoxia, and Hallmark Coagulation and away from pathways related to antigen presenting cells and T-cell signaling, but these shifts were seen only in the fractions of whole blood RNA, not in absolute RNA levels (**Data Files 16-17**). Blood cell type deconvolution did not identify any cell fractions or quantities associated with BAL Hgb (**Data File 18**).

### External Validation Cohorts

To validate the relationship between BAL Hgb and key biological pathways, we identified two additional cohorts. ***TRANSPIRE:*** 65 post-HCT BALs collected between 2019-2025 were available (NCT04098445, **Table S7**). Blood-tinged color was observed in 8/65 BALs at a median 60 days post-HCT (IQR 40-141), conferring a 1-year mortality of 63% compared to 19% for non-bloody BALs (5/8 vs. 11/57, p=0.018). ***Utrecht:*** 32 post-HCT BALs collected between 2005-2016 from the Princess Máxima Hospital in Utrecht, the Netherlands were available (**Table S8**). Blood-tinged color was observed in 6/32 BALs at a median 52 days post-HCT (IQR 21-99), conferring a 1-year mortality rate of 50% compared to 35% for non-bloody BALs (3/6 vs. 9/26, p=0.65).

In both validation cohorts, ordinal BAL color correlated with BAL Hgb (TRANSPIRE ρ=0.59; Utrecht ρ=0.59, both p<0.001). Per log10 increase in BAL Hgb, 1-year mortality rose significantly in TRANSPIRE (OR 5.0, 95% CI 1.4-18.0, p=0.013) and non-significantly in Utrecht (OR 1.86, 95% CI 0.96-3.6, p=0.064).

BAL from both cohorts was assayed on the same multiplex cytokine assay as the PTCTC cohort, allowing us to apply the PTCTC-derived factor-scoring weights to cytokine measurements in TRANSPIRE and Utrecht (**Table S9**). Correlations with BAL Hgb recapitulated the PTCTC hierarchy: factor 1 (stromal-derived chemokines and IL6) correlated strongly (TRANSPIRE ρ=0.72, Utrecht ρ=0.76, both p<0.001), factor 2 (IL1/TNF-driven inflammation) correlated moderately (TRANSPIRE ρ=0.36, p=0.004; Utrecht ρ=0.52, p=0.003), and factor 3 (NK/T-cell cytotoxic activation markers) correlated weakly (TRANSPIRE ρ=0.18, p=0.148; Utrecht ρ=0.45, p=0.010, **Figure S3**, top). Cytokine factors derived de novo within each validation cohort correlated closely with the projected PTCTC factors (ρ=0.873-0.964, p<0.001), indicating that the PTCTC-defined factors captured similar dimensions of cytokine variation across cohorts. Finally, individual factor 1 (e.g. TNFSF13B, CCL13, IL6) showed strong associations with BAL Hgb in both cohorts (p<0.001, **Figure S3,** bottom, **Data Files 19-20**).

## DISCUSSION

In this study, we evaluated 322 BALs from 253 pediatric HCT patients enrolled across 32 children’s hospitals with a range of pulmonary complications. Approximately 25% of samples showed some degree of bleeding, ranging from pink-tinged to dark red. BAL Hgb showed a dose-response relationship with outcomes: as BAL Hgb increased, survival worsened and duration of mechanical ventilation lengthened. These findings reinforce that post-HCT pulmonary hemorrhage is not a binary phenomenon but rather a severity continuum.

Several pathobiologic insights refine our current understanding of post-HCT pulmonary hemorrhage. ***First***, BAL Hgb levels were linked to an increase in hemolysis by-products that are themselves injurious. Cell-free Hgb scavenges nitric oxide, is a powerful oxidant, increases lung permeability, and is a well-known trigger of microvasculature complications in acute and chronic hemolytic diseases ranging from sickle cell disease to sepsis.^28,56–62^ Further, intratracheal cell-free Hgb induces inflammatory lung injury in mice, which is exacerbated by alveolar hyperoxia.^27^ Free iron is also highly oxidizing and intratracheal delivery of free iron induces a strong inflammatory lung injury followed by pulmonary fibrosis in mice.^63–66^ Thus it is likely that patients with DAH, particularly those ventilated with high FiO2, may suffer secondary lung injury from the sequelae of blood in the airspace.^24^ Whether binding cell-free Hgb and/or chelating free iron can mitigate this injury warrants direct testing.^67–71^

### Second

increasing BAL Hgb was accompanied by a progressive loss of hemolysis scavenging and metabolism capacity. Key extracellular mechanisms to control hemolysis include the liver-derived scavenger haptoglobin and hemopexin; hemopexin increased with bleeding but haptoglobin did not, and their ratios to Hgb fell, indicating the scavenger supply failed to keep pace with heme load.^72^ Intracellularly, alveolar macrophages use erythrophagocytosis, Hgb/haptoglobin/CD163 endocytosis, heme/hemopexin/CD91 endocytosis, and other mechanisms to clear erythrocytes and hemolysis products.^72^ The macrophage phagolysosome and cytosolic HMOX-1 further liberate free iron and bilirubin and ferritin rapidly binds the iron. Here too, HMOX-1 and ferritin increased with pulmonary bleeding while the HMOX-1-to-Hgb and Ferritin-to-Fe ratios declined, suggesting decreased capacity at the extremes of hemorrhage. Our transcriptome data further show decrease alveolar macrophage signaling and imputed abundance, mirroring recent findings in murine pristane-induced DAH.^73^ Although not measured here, cell-free Hgb can trigger TLR4, MyD88, and NLRP3 activation in alveolar macrophages, and iron-overloaded (hemosiderin-laden) macrophages can develop impaired phagocytosis, lipid peroxidation, and ferroptosis.^29,74,75^ Together, these findings nominate alveolar macrophages as a therapeutic target, and future studies may support trials to strengthen, reprogram, or even transplant alveolar macrophages in order to restore lung homeostasis after pulmonary bleeding.^76–78^

### Third

although BAL Hgb levels correlated with a broad range of BAL cytokines, the *strongest* associations were seen for a set of monocyte- and stromal-directed chemokines and growth factors, led by the monocyte chemoattractant proteins MCP-1 through MCP-4 (CCL2, 7, 8, 13) together with CCL1, CCL19, CCL21, CXCL5, CXCL12, IL6, PDGF-AA, and (latent Factor 1, **Figures 3A** and **5B**). As BAL Hgb increased, these cytokines concentrated in the alveolar space more than in the plasma, strongly suggesting local production rather than spillover from a systemic immune response. Moreover, the statistical effect modification we observed suggests these cytokines are not only related to pulmonary bleeding, but to the relationship between pulmonary bleeding and death. Although we could not delineate the cell-specific source for each cytokine, the literature supports their production by injured perivascular cells, bronchial endothelium, alveolar epithelium, lung fibroblasts, and alveolar macrophages across diverse forms of cell injury.^79–84^ The MCPs in particular bind to CCR2 on inflammatory monocytes, promoting chemotaxis and a pro-inflammatory phenotype seen in acute lung injury as well as pulmonary fibrosis.^85–91^ However, the importance of monocyte chemotaxis in DAH is sparsely discussed in the literature beyond one study of 6 adult HCT patients, a recent study of non-HCT children, and several murine studies of pristane-induced DAH.^73,92,93^ Monocyte trafficking to the site of a bleed could be protective, since iron-overload can promote monocyte erythrophagocytosis and heme- and iron uptake, but could also be injurious if it drives a pro-inflammatory state.^94–98^ Therefore, more studies are needed to determine whether therapeutic manipulation of the monocyte chemotaxis axis will ultimately benefit post-HCT patients with DAH.

### Fourth

BAL Hgb was strongly linked to increased epithelial and stromal gene expression programs relating to alveolar epithelial cells, collagen deposition, and FGFR signaling. Although pulmonary hemorrhage is often considered an endothelial disorder, this is an important reminder of the impact of bleeding on the respiratory epithelium. Oxidized Hgb (metHgb) applied to cultured murine and human alveolar epithelial type II cells directly increases paracellular permeability and triggers release of CCL2, CXCL8, and IL6.^70,27^ Our gene expression data show one of the top genes associated with BAL Hgb was SFTPC, a hallmark of alveolar epithelial type II cells, and pathway analysis consistently identified increased FGFR signaling, which is important in lung injury recovery.^99,100^ Together these results illuminate a multifactorial complex interaction in the alveolar space that defines key pathways in post-HCT pulmonary hemorrhage.

The limitations of this study include the following. First, our study did not include physician adjudication of DAH and could not differentiate bleeding source as alveolar, tracheal, or aspirated oronasal bleeding. It is possible that some BAL Hgb could reflect bronchoscopy-related mucosal injury, although this is less likely to cause high levels of bleeding. Second, details about BAL volume instilled vs. recovered (fractional yield), lung regions lavaged, order and pooling of BAL aliquots, and other procedural details were not available and likely varied by center; these could each account for variance in the observed dataset. Third, our study did not directly measure intracellular vs. extracellular Hgb in the alveolar space, as the BAL storage lesion led to near-complete RBC lysis upon first thaw. Fourth, our study did not capture treatments received for bleeding (e.g. immunosuppression, transfusions, anti-fibrinolytics) and thus cannot evaluate the efficacy of these treatments. Fifth, we did not adjudicate specific contributors to mortality and we cannot precisely say whether deaths were due to refractory hypoxemia, other organ failure, exacerbation of infection, development of new infection, redirection of care, etc. As is common in critically ill ICU populations, it is likely that non-survivors experienced many of these which together contributed to death. Finally, as with all cross-sectional human studies, we cannot attribute a causal link between any factors associated with hemorrhage or hemorrhage-related mortality.

In conclusion, our data identify post-HCT pulmonary hemorrhage as a severity continuum marked by significant lung burden of hemolytic products, decrease in heme-metabolism capacity, increase in stromal chemokines and IL6, and gene expression programs indicating epithelial injury and repair. Future studies are needed to determine which of these axes can be affected to improve the survivability of this post-HCT complication.

## Data Availability

DATA SHARING STATEMENT: Raw sequencing files and instructions to request download are available under controlled access on NIH dbGaP (https://www.ncbi.nlm.nih.gov/projects/gap/cgi-bin/study.cgi?study_id=phs001684.v4.p1). Individual-level data are available indefinitely. Code and processed anonymized individual-level data files are available on GitHub (https://github.com/zinterm/pedBMT_BALseq). For original data, please contact Matt Zinter.

## ACKNOWLEDGMENTS

This work was supported by the Rally Foundation (GC and MSZ) and the Society for Critical Care Medicine (GC and MSZ). Additional funding provided through NIH grants R01HL180864 (MSZ), K23HL146936 (MSZ), R03HL171423 (MSZ), K12HD000850 (MSZ), the American Thoracic Society (MSZ), the Pediatric Transplantation and Cell Therapy Foundation (MSZ), and the National Marrow Donor Program Amy Strelzer Manasevit Grant (MSZ). Funding for the TRANSPIRE cohort provided through NIH grant R01HL157392 (SMD, SBG). JJB acknowledges support of the NIH/NCI Cancer Center Support Grant P30CA008748. This work is the result of NIH funding, in whole or in part, and is subject to the NIH Public Access Policy. Through acceptance of this federal funding, the NIH has been given a right to make the work publicly available in PubMed Central.

## AUTHORSHIP CONTRIBUTIONS

Conceptualization: MSZ, GC, CCD

Methodology: MSZ, GC, CCD

Investigation: all authors

Data acquisition: all authors

Visualization: MSZ, GC

Funding acquisition: MSZ, GC, SMD, SBG

Project administration: MSZ, GC, CCD

Supervision: MSZ, GC

Writing – original draft: MSZ, GC

Writing – review & editing: all authors

## CONFLICTS OF INTEREST

MSZ discloses provisional patent filing No. 64/150,292. CCD discloses consulting and advisory board work (Jazz Pharmaceuticals; Alexion Inc.). JJA discloses consulting and advisory board work (AscellaHealth; Takeda). TCQ discloses speaker bureau, consulting and advisory board work (Alexion AstraZeneca Rare Disease; Jazz Pharmaceuticals). HA-A discloses research support (Adaptive). All other authors declare that they have no competing interests. JJB discloses consulting and advisory board work (Sobi, Genetix, Beam Tx, Vertex, Alexion, Yas Clinic / Abu Dhabi Stem Cell Center, DSMB; Advanced clinical, CTI, Cellectis).

---

**Figure S1.**
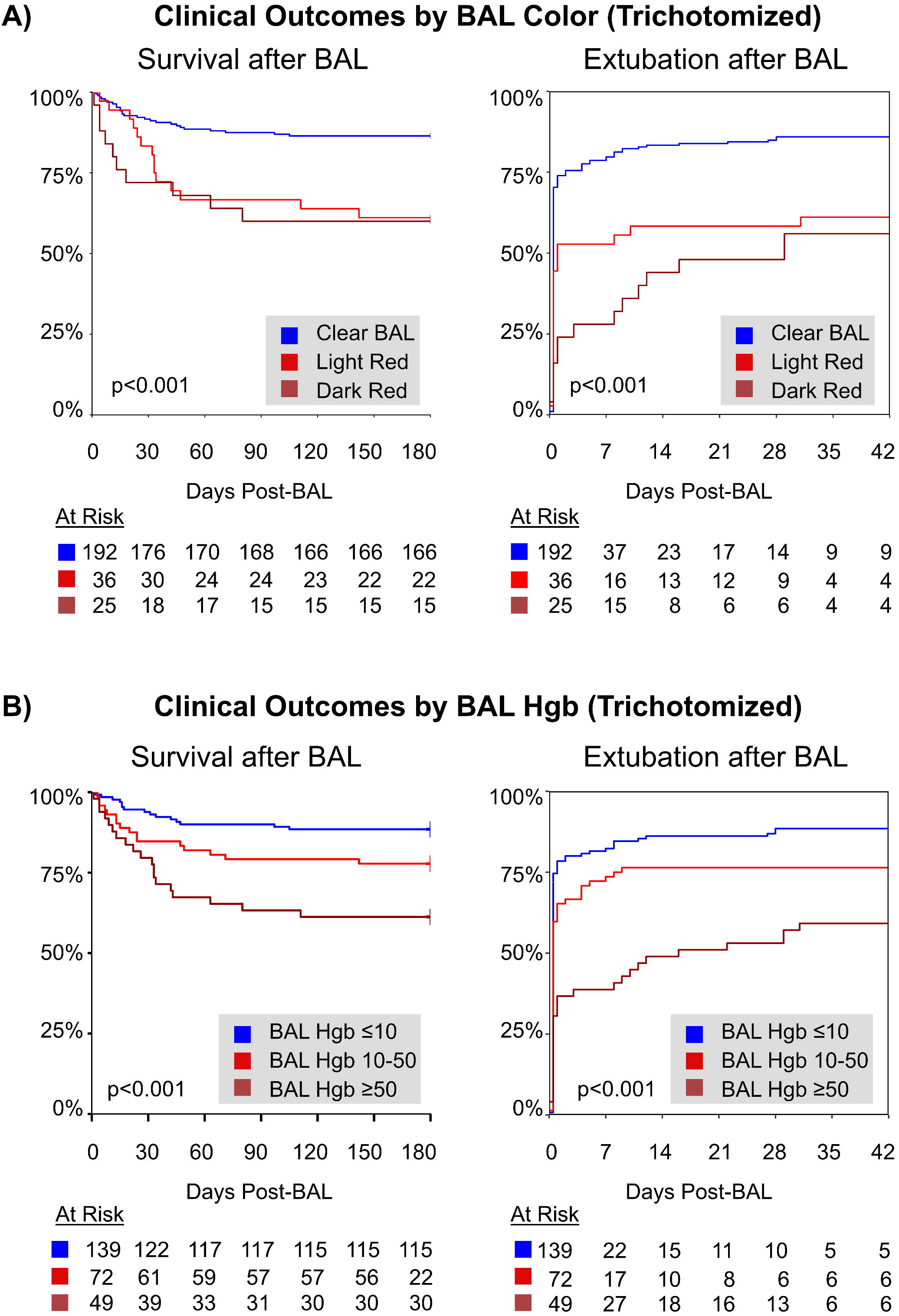
**Legend: (A) Outcomes by BAL color.** The most recent sample from each patient was used for outcomes analyses. Differences in survival from the time of BAL through hospital discharge or day +180 were plotted according to BAL color and assessed with the log-rank test. Differences in the cumulative incidence of extubation (alive) from the time of BAL through hospital discharge or day +42 were plotted according to BAL color and assessed with the competing risks regression function. **(B) Outcomes by BAL Hgb.** The BAL Hgb cutoff of 50 mg/dL was selected as the optimal cutoff and the cutoff 10 mg/dL was selected as the next optimal cutoff for 180-day survival analysis using the maximally select rank/log-rank statistic (*maxstat*). Differences in survival from the time of BAL through hospital discharge or day +180 were plotted according to BAL Hgb and assessed with the log-rank test. Differences in the cumulative incidence of extubation (alive) from the time of BAL through hospital discharge or day +42 were plotted according to BAL color and assessed with the competing risks regression function. Abbreviations: BAL (bronchoalveolar lavage), HCT (hematopoietic cell transplantation), Hgb (hemoglobin).

**Figure S2.**
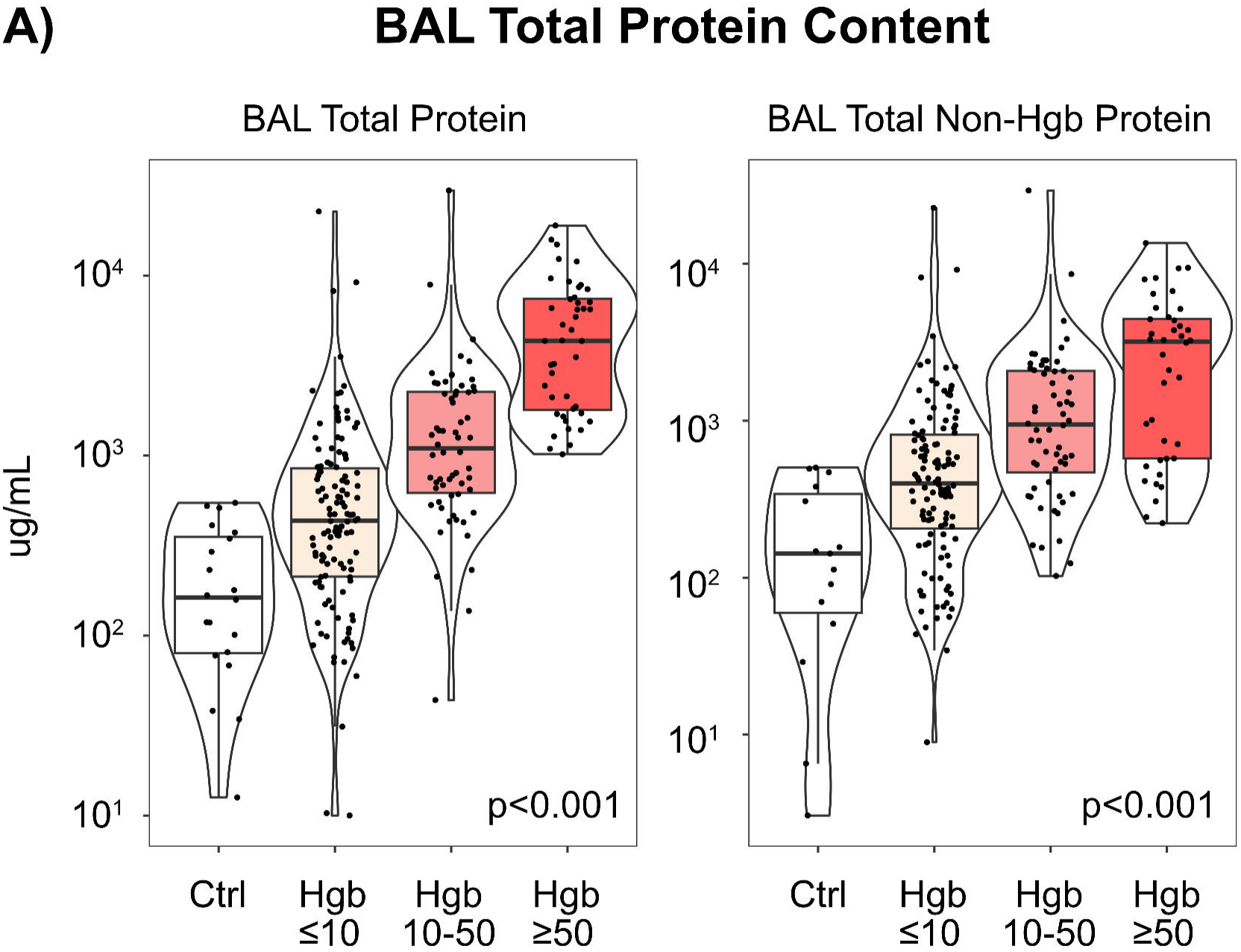
**Legend: (A) BAL total protein content.** Protein measurements available for n=228/332 HCT samples. **Abbreviations:** BAL (bronchoalveolar lavage), HCT (hematopoietic cell transplantation), Hgb (hemoglobin).

**Figure S3.**
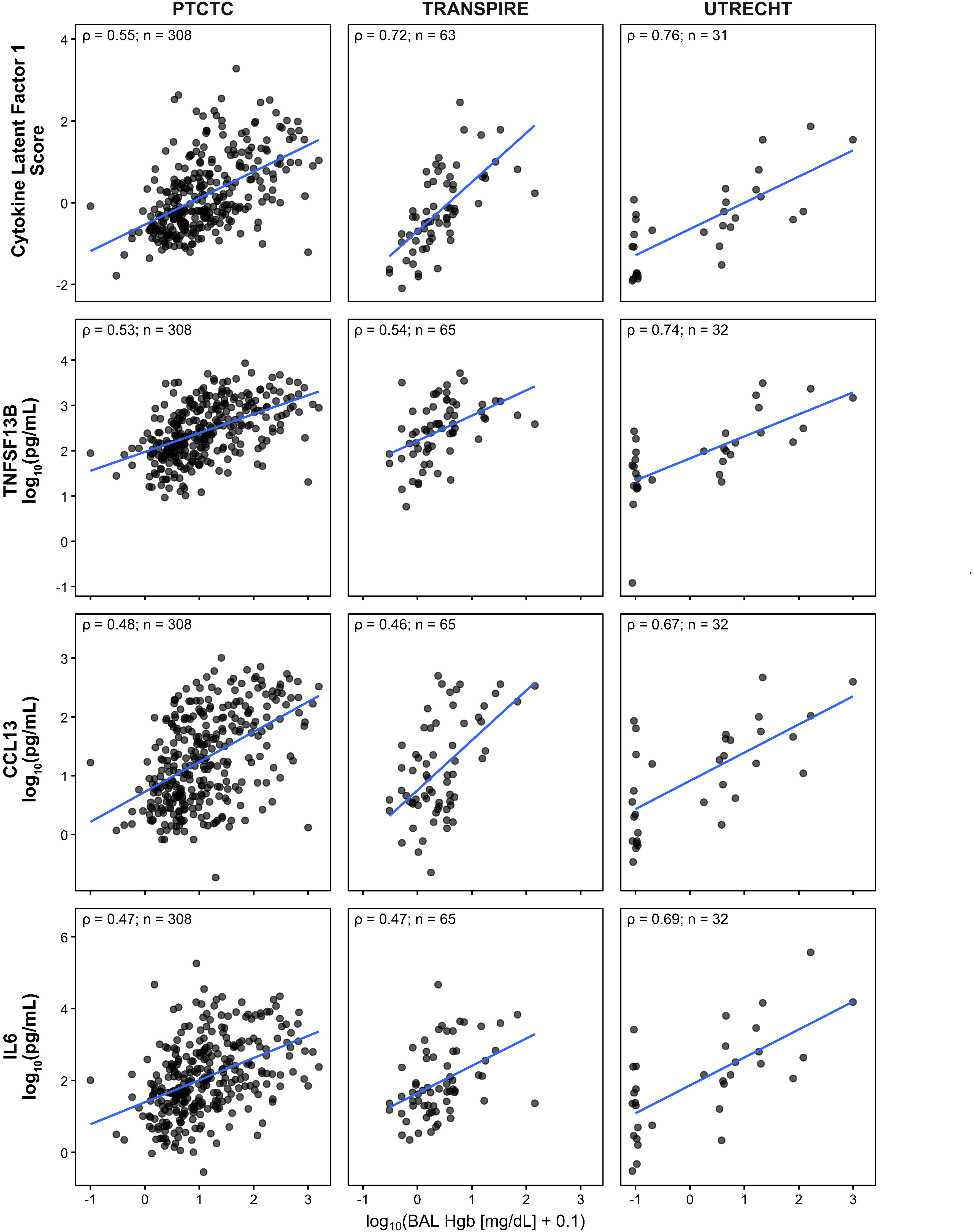
**Legend: (A) Association between BAL Hgb and key BAL cytokines.** Cytokine latent factors were derived in the PTCTC cohort and recreated in the TRANSPIRE and Utrecht cohorts. Correlation between BAL Hgb (x-axis) and cytokine Latent factor 1 (y-axis) is shown in the top row for all three cohorts separately. In the bottom 3 rows, correlation between BAL Hgb (x-axis) and 3 example cytokines structurally related to latent factor 1 (TNFSF13B, CCL13, IL6, y-axes) are shown. Spearman rho correlations are shown with approximate linear regression fit lines in blue. Abbreviations: PTCTC (Pediatric Transplant and Cell Therapy Consortium), TRANSPIRE (Hgb (hemoglobin).

## Notes

### Author Declarations

The primary cohort (PTCTC cohort) was approved under the minimal-risk category using UCSF IRB 14-13546 and 16-18908. The study was also independently reviewed and approved by the IRB at each participating sites under the minimal risk category (all 32 sites listed in Table S1). The first validation cohort (TRANSPIRE) was approved by the Cincinnati Children's Hospital and Medical Center (CCHMC) single IRB under the minimal risk category with all other participating sites listed in Table S2 relying on the CCHMC sIRB. The second validation cohort (UTRECTH) was approved by the University Medical Center, Utrecht and Princes Maxima Children's Hospital IRB under the minimal risk category using IRB #05/143 and #11/063.

