## Supplemental Materials for "Alveolar hemoglobin and localized lung inflammation define a mortality continuum in post-HCT pulmonary hemorrhage"

**METHODS**

**Patients:** Patient enrollment has been described previously (PMID 38783139). At participating pediatric centers, we screened all HCT patients who were preparing to undergo clinically-indicated bronchoscopic BAL for diagnostic assessment of pulmonary disease of any suspected type, including infectious or non-infectious etiologies (NCT02926612). Patients typically presented with respiratory symptoms (e.g. cough, dyspnea, work of breathing) and/or chest imaging findings (e.g. ground glass nodules, peribronchial thickening, opacities), and/or decline in pulmonary function testing concerning for occult infection or alloreactive process (e.g. GVHD). Whether and when bronchoscopy was performed was not dictated by the study. Of note, patients with clear reasons for post-HCT lung injury (e.g. blood culture positive sepsis, nasal PCR positive for influenza, etc) may be under-represented in this cohort, as their treating teams may have considered bronchoscopy was unnecessary for diagnostic confirmation. Prior to specimen collection, patients or their guardians were approached for consent under local IRB approval at each site (UCSF IRB #14-13546, #16-18908) in accordance with the Declaration of Helsinki.

**Biospecimen collection:** Sample procurement has been described previously (PMID 38783139). Bronchoscopy and BAL were performed at the discretion of the treating team according to local institutional protocols, by pediatric pulmonologists trained in fiberoptic bronchoscopy, with anesthesia provided by anesthesiologists or critical care physicians. Non-bronchoscopic BAL (“mini-BAL”, “blind BAL”) was not used. The study did not specify a lavage protocol; the clinical pulmonologist selected the target lung region, typically diseased areas identified on preceding chest imaging or physical exam, and generally instilled 3-6 aliquots of 10mL sterile saline. The volume of lavage returned was not routinely recorded, and the clinical team typically pooled aliquots immediately after collection without separating them for analysis. Once BAL fluid (BALF) had been set aside for clinical testing, the remaining unfractionated lavage was transferred into sterile cryovials that were placed on dry ice within 15 minutes of collection. Whole blood (2.5-5mL) was also drawn during the BAL procedure, typically within 30 minutes of the lavage and separated into PAXgene tubes and EDTA tubes for further processing. Blood in EDTA tubes was centrifuged at 3000g x10min at 4°C, plasma was separated, and all specimens were stored at -70ºC until processing**.**

**Clinical protocols and data collection:** The treating team determined which clinical microbiologic tests were performed; these typically included culture for bacteria, fungus, and AFB; multiplex PCR for respiratory viruses; galactomannan antigen; and cytology for PCP. At the discretion of each site, additional molecular diagnostics such as PCR for atypical bacteria or fungi were used. Supportive care after BAL was likewise left to the treating team. Trained study coordinators at each site documented patient demographics, medical history, and transplant-specific data. The most recent clinically measured ANC and ALC prior to BAL were also recorded. BAL microbiologic results were documented and were not considered final until 4 weeks after collection. Patients were followed until hospital discharge with no loss to follow-up.

**BAL bleeding assays:** BAL samples were evaluated by one reviewer at the time of first complete thaw using a continuous color scale, which was later collapsed to clear, yellow, and six approximate shades of red. For hemoglobin measurement, samples thawed on ice were gently mixed with a wide bore pipette, and were processed neat or in 1:10 dilution (if visibly bloody) using a clear flat-bottom plate and the Sigma Hemoglobin Assay kit (MAK115) with a Tecan Spark 10M plate reader. For total bilirubin, samples were processed neat and the vanadate oxidation method was used instead of the Jendrassik-grof method to minimize the effect of hemolysis (MyBioSource MBS8305392). For total 2^+^/3^+^ unbound iron, samples were processed neat using the Invitrogen EEA009 kit. Ferritin and hemopexin were multiplexed and calculated using 1:1000 sample dilution and haptoglobin and HMOX-1 were multiplexed and calculated using a 1:3 sample dilution, both with the MesoScaleDiscovery R-plex platform, SQ120 plate reader, and Discovery Workbench software.

**BAL total protein assay:** Approximately 1mL of BAL underwent thaw at room temperature, followed by transfer to a 15mL conical TPP tube and “soft” centrifugation at 500g x10min at 4°C. The supernatant was used with the Pierce BCA Protein assay with absorbance read at 562nm using a BioTek plate reader.

**BAL and plasma cytokines:** 200uL of thawed BAL underwent centrifugation at 2000g x 10min at 4°C, and 125uL of BAL supernatant as well as 125uL of plasma were sent to Eve Technologies for 96-plex cytokine testing using the MilliporeSigma Milliplex HD48A/B panels. Analyte measurements above the highest standard were rerun in dilution where possible and values were imputed as 1.5*STD8. Analyte measurements below the lowest standard were imputed as 0.5*STD1. Analyte measurements that failed due to sample viscosity, bead count, or other reasons were treated as missing.

**BAL and whole blood RNA extraction:** BAL underwent RNA extraction as previously described (PMID 38783139). Briefly, 200 µL of BAL was combined with 200 µL DNA/RNA Shield (Zymo) and 0.5mm glass bashing beads (Omni) for 5 cycles of 25 seconds bashing at 30Hz, with 60 seconds of rest on ice between each cycle (TissueLyser II, Qiagen). Subsequently, samples were centrifuged for 10 minutes at 4°C and the supernatant was used for column-based RNA extraction with DNase treatment according to the manufacturer’s recommendations (Zymo ZR-Duet DNA/RNA MicroPrep Kit). Blood RNA extraction of PAXgene tubes was previously described (PMID 40694427). Briefly, 1.7mL of peripheral blood mixed with PAXgene reagent underwent 10 minutes centrifugation, was washed with PBS, re-centrifuged for 10 minutes, and the pellet was combined with 100uL DNA/RNA Shield, treated with Proteinase K, and underwent a magnetic bead-based extraction with DNase treatment according to the manufacturer’s recommendations (Zymo Quick-RNA Magbead Kit).

**BAL and whole blood RNA Sequencing:** As previously described, library preparation utilized a miniaturized version of New England Biolabs UltraII Non-Directional RNA Library Prep Kit (protocol published previously: dx.doi.org/10.17504/protocols.io.tcaeise). Reagents were dispensed using the Echo 525 (Labcyte), and libraries were cleaned with Ampure-XP beads on a Beckman Coulter Biomek NX^P^ instrument. Libraries then underwent 19 cycles of polymerase chain reaction (PCR) amplification and size selection to a target of 300 to 700 nucleotides (nt), and were pooled to achieve approximately even sequencing depth. Twenty-five picograms (pg) of External RNA Controls Consortium (ERCC) pooled standards were spiked-in to each sample after RNA extraction and before library preparation to serve as internal positive controls (Thermo Fisher Scientific Cat. No 4456740). In addition, to identify contamination in laboratory reagents and the laboratory environment, each batch contained 2 samples of 200 µL sterile water and 6-8 samples of 200 µL HeLa cells taken from a laboratory stock and processed identically to patient samples, in order to account for laboratory- and reagent-introduced contamination. Samples were first sequenced at shallow depth on an Illumina iSeq instrument and subsequently pooled across lanes of an Illumina NovaSeq X instrument and sequenced to a target depth of 40 million read-pairs with sequencing read length of 125 nt.

**Gene expression (gene counts):** Resultant fastq files were processed using CZID pipeline version 7.1, which is described in detail on czid.org (PMID 33057676). Briefly, this protocol involves Illumina adapter removal (Trimmomatic), quality filtering (PriceSeq package) and Lempel–Ziv–Welch complexity filtering. After quality filtration, hg38 aligning transcripts were identified using splice-variant agnostic alignment (kallisto) and hg38-aligning transcripts underwent further underwent exclusion of mitochondrial, ribosomal, and non-protein-coding transcripts. Genes not detected in >25% of samples were removed, leading to detection of a median 18,480 protein-coding transcripts per BAL (IQR 16,829-18960) and a median 15,565 transcripts per whole blood sample (IQR 14,611-16,006). The dataset was then further subset for samples with >50k total reads to protein-coding genes (0 BAL and 9 blood samples were removed).

**Microbiome (metatranscriptome):** Within the CZID pipeline, human-subtracted fastq files underwent alignment to the NCBI nt/nr database using GSNAP with a minimum alignment length greater than 36. Duplicate reads were added back in and taxa counts were generated with associated metrics of percentage identity, contig length and e-value to the nearest NCBI hit. To reduce spurious associations due to ambiguous alignments, taxa were excluded if they (1) aligned to archaea or uncultured microorganisms, (2) had 6 or fewer total reads, (3) had less than 100 nt alignment length, or (4) had less than 80%, 90% or 95% nucleotide percentage identity for viruses, eukaryotes and bacteria, respectively. In addition, samples with low biomass (less than 100 pg) were further filtered to keep only taxa with 10 or more transcripts forming a contig of 250 nt or more with 80% or more percentage identity to the nearest NCBI hit. Low biomass samples are susceptible to contamination. We previously showed that a positive control spike-in to each sample can be used to back-calculate the original RNA mass of the sample and its various components (PMID 38783139). Since each BAL microbiome consists of contributions from the patient and externally-introduced contaminants, we then calculated the unique contamination profile of the water and HeLa samples for each sequencing batch, and subtracted the mean + 2SD RNA mass of each contaminant taxa from the patient samples processed in the respective batch. Mass-transformed and contamination-adjusted values were used for downstream analysis. Assignment of sequencing detection of pathogens was performed using previously described pathogen lists and algorithms (PMID 38783139). Briefly, samples were considered to have potential pathogens if contaminant-subtracted RNA from (1) a pathogenic viral genus or species was detected at ≥1 pg, or (2) from a potentially pathogenic bacterial genus or species was detected at mass ≥100pg with ≥40% bacterial RNA dominance, or (3) from a potentially pathogenic eukaryotic or fungal genus or species was detected at a mass ≥100pg.

**Statistics:** Count and continuous variables were summarized using numbers and percentages or medians and interquartile ranges, as appropriate. Outcome data were analyzed using the most recent sample from each patient with time-to-event analyses using Kaplan-Meier function and Cox proportional hazards regression models or cumulative incidence function with competing risks regression. Relationships between BAL Hgb and categorical or continuous variables were described using Wilcoxon-rank sum tests and Spearman non-parametric correlation coefficients, respectively. Log_10_-transformed cytokines underwent dimensionality reduction using minimum-residual (minres) exploratory factor analysis (EFA) with oblimin rotation and regression-determined scores (psych). Relationships between BAL Hgb, cytokines, and mortality were tested using logistic regression models with interaction terms and difference in marginal effects analyses. Relationships between BAL Hgb and gene expression were tested using negative binomial models with repeat samples of the same patient accounted for using patients as mixed effects (limma, voom, dream, variancePartition). We analyzed gene expression according to (1) relative (fractional) gene expression using within-sample scaling to sequencing depth and (2) quantitative (absolute) gene expression using external spike-ins to approximate absolute RNA mass. Differentially expressed genes were summarized at the pathway level using MSigDB Hallmark, Reactome, and Gene Ontology databases with self-contained and competitive gene set testing (fry, cameraPR). BAL and blood cell fractions were imputed using CIBERSORTx and recent reference single cell atlases from Sikkema et al and Jin et al. All analyses involving more than 10 comparisons used Benjamini-Hochberg adjusted p-values to address multiple hypothesis testing unless otherwise stated.

**External Validation Cohorts:** TRANSPIRE BAL samples were available as BAL supernatant; Utrecht BAL samples were processed neat. For both samples, hemoglobin and cytokine assays were performed as described above. Associations between ordered color and BAL Hgb were assessed using Spearman correlation and association between BAL color (dichotomized) and 1-year survival was assessed using the Fisher exact test. To test for association between BAL hemoglobin and BAL cytokines, we first re-created (projected) cytokine latent factors by summing all (log_10_(cytokine) – µ_PTCTC_cohort)_/σ_PTCTC_cohort)_) in each validation cohort, with each cytokine each weighted by the original fixed regression factor-score weights from the PTCTC cohort. We then calculated correlations between projected cytokine latent factors and BAL Hgb using Spearman correlation. To test whether the projected latent factors were similar to de novo constructs, we independently fit EFA models and then compared projected vs de-novo factors using loading Tucker’s Congruence coefficient, which measures how similar a factor’s cytokine loading patterns are between cohorts.

**Data and materials availability:** Raw sequencing files and instructions to request download are available under controlled access on NIH dbGaP: <https://www.ncbi.nlm.nih.gov/projects/gap/cgi-bin/study.cgi?study_id=phs001684.v3.p1>. Individual-level data are available indefinitely. Code and processed anonymized individual-level data files are available on GitHub: <https://github.com/zinterm/pedBMT_BALseq>. Results of statistical analyses are available in Supplemental Data Files.

**Table S1. Pediatric Transplant Cell Therapy Consortium Investigators**

| **Site** | **Site Name** | **Site PI** | **Specialty** | **Research Coordinators, Support Staff** |
| --- | --- | --- | --- | --- |
| AUS | Children's Hospital at Westmead | Peter J. Shaw | BMT | Jun Cai |
| AZ | Phoenix Children's Hospital | Erin M. Kreml | ICU | Brian Burrows, Jessica Twyford |
| CA | Children’s Hospital Los Angeles | Hisham Abdel-Azim | BMT | Anju Nair, Sandy Gutierrez |
| CA | UCLA | Theodore B. Moore | BMT | LaMarr Taylor Smith, Andres Vargas |
| CA | UCSF-San Francisco | Matt Zinter | ICU | Kevin Magruder, Anne McKenzie |
| CA | UCSF-Oakland | Nahal Lalefar | BMT | Ad hoc |
| CAN | Cancer Care Manitoba | Geoffrey D.E. Cuvelier | BMT | Laura Keuler, Erin Richards |
| CO | Children's Hospital Colorado | Amy K. Keating | BMT | Garrett Donegan, Joanna Wozniak, Steven Kyker |
| DC | Children's National | Benjamin Hanisch | ID | Alexa Yarish |
| FL | Nicklaus Children's | Kamar Godder | BMT | Guido Elias, Kristofer Rosales |
| FL | University of Florida, Gainesville | Paul Castillo | BMT | Giselle Moore-Higgs, Beate Greer, Joshua Terrell |
| GA | Emory | Muna Qayed | BMT | Andrea Peters, Ashley Griffin |
| IL | Lurie Children's | Sonali Chaudhury | BMT | Olga Jonas, Dian’Ella Ramsey |
| IN | Riley Children's | Courtney M. Rowan | ICU | Kirsten Ramberg, Jill Mazurczyk, Andrea Hudgins |
| MA | Boston Children's | Christine N. Duncan | BMT | Lauren Leonard, Sophie Silverstein, Miranda Fry |
| MI | Helen DeVos Children's | Aly Abdel-Mageed | BMT | Jennifer Hanenburg |
| MN | University of Minnesota | Janet R. Hume | ICU | Lexie Goertzen |
| MN | Mayo Clinic | Shakila P. Khan | BMT | Julia Byrne, Becky Winslow-Rain |
| MS | Children's Hospital Mississippi | Dereck B. Davis | BMT | Sarah Elkin, Katie Williams, Michelle Kimble |
| NC | Duke University | Paul L. Martin | BMT | Lucy Harris, Linda Brown |
| NJ | Hackensack | Shira J. Gertz | ICU | Elana Smilow, Gina Dovi, Jeanette Haugh |
| NY | Columbia | Prakash Satwani | BMT | Aaleen Cox, Chez Brivett, Brian Volonte |
| NY | Memorial Sloan Kettering/Cornell | James S. Killinger | ICU | Jennifer Sollitto, Jennifer Direnzo |
| OH | Cleveland Clinic | Rabi Hanna | BMT | Rawan Nawabit, Alexis Smith |
| OH | Nationwide | Jeffrey J. Auletta | BMT | Clelie Peck, Kelly Ortman, Mary Scholz |
| PA | Children’s Hospital of Philadelphia | Julie C. Fitzgerald | ICU | Jenny Bush, Mary Diliberto, Martha Sisko |
| PA | Pittsburg | Jessie L. Barnum | BMT | Olga Greg |
| SC | Medical University South Carolina | Michelle P. Hudspeth | BMT | Jared Hortman |
| TN | St. Jude | Caitlin Hurley | ICU | Ad hoc |
| TX | MD Anderson | Kris M. Mahadeo | BMT | LaTarsha Williams, So Jung Hong |
| TX | Methodist San Antonio | Troy C. Quigg | BMT | Candace Taylor, Marisa Palacios |
| WI | Medical College of Wisconsin | Rachel Phelan | BMT | Adam Fiebelkorn, Melissa Schussman |

| **Site** | **Site Name** | **Site PI** | **Specialty** |
| --- | --- | --- | --- |
| OH | Cincinnati Children's Hospital Medical Center | Kristen Ruff  Jason C. Woods  Stella M. Davies  Kasiani Myers  Jane Koo | Pulmonology  Pulmonology  BMT  BMT  BMT |
| CA | University of California, San Francisco, Benioff Children's Hospital | Gabriel Salinas Cisneros  Fernando Urrego  Ruth Siew  Matt S. Zinter | BMT  Pulmonology  Pulmonology  Critical Care |
| CO | Children's Hospital Colorado / University of Colorado | Robin R. Deterding  Paul Houin  Hesham Eissa | Pulmonology  Pulmonology  BMT |
| MA | Boston Children's Hospital | Jonathan M. Gaffin  Wai Wong  Leslie E. Lehmann | Pulmonology  Pulmonology  BMT |
| MN | University of Minnesota | Samuel B. Goldfarb  Margaret L. MacMillan | Pulmonology  BMT |
| PA | Children's Hospital of Philadelphia | Julian L. Allen  Lisa R. Young  Maureen B. Parenti  Jason L. Freedman | Pulmonology  Pulmonology  Pulmonology  BMT |
| TX | Texas Children's Hospital / Baylor College of Medicine | Manuel de Jesus Silva Carmona  Erin E. Doherty | Pulmonology  BMT |
| WA | Seattle Children's Hospital / Fred Hutchinson Cancer Center | Matt F. Abts  Scott Baker | Pulmonology  BMT |

**Table S2. TRANSPIRE Investigators**

**Table S3. Healthy Controls**

| **No.** | **Age** | **Sex** | **Race** | **Ethnicity** | **Baseline Condition** | **Indication for BAL** |
| --- | --- | --- | --- | --- | --- | --- |
| 1 | 9.76 | M | White | Not Latino | Healthy | Chronic cough |
| 2 | 9.00 | M | Multi-Racial | Latino | Healthy | Moderate persistent asthma |
| 3 | 0.96 | M | Unknown | Unknown | Healthy | Obstructive sleep apnea |
| 4 | 0.27 | M | White | Not Latino | Healthy | Wheezing, noisy breathing |
| 5 | 1.08 | M | Multi-Racial | Not Latino | Healthy | Recurrent croup and pneumonia |
| 6 | 10.88 | F | Multi-Racial | Not Latino | Healthy | Chronic cough |
| 7 | 2.93 | F | Unknown | Unknown | Healthy | Chronic cough |
| 8 | 0.73 | M | Black | Not Latino | Premature (23wk), Bronchopulmonary dysplasia | Airway eval in setting of tracheostomy, home ventilation |
| 9 | 3.56 | M | White | Not Latino | Focal epilepsy | Chronic cough, aspiration |
| 10 | 4.45 | M | Multi-Racial | Latino | Congenital heart disease (repaired) | Airway eval in setting of tracheostomy, home ventilation |
| 11 | 18.21 | M | White | Not Latino | Healthy | Obstructive sleep apnea |
| 12 | 16.15 | F | Multi-Racial | Latino | Healthy | Asthma, chronic cough |
| 13 | 3.57 | M | Black | Not Latino | Premature (24wk), Bronchopulmonary dysplasia | Airway eval in setting of tracheostomy, home ventilation |
| 14 | 17.84 | M | Asian | Latino | Healthy | Eosinophilic Esophagitis, chronic cough |
| 15 | 1.16 | M | Multi-Racial | Latino | Congenital heart disease (repaired), tracheomalacia | Airway eval in setting of tracheostomy, home ventilation |
| 16 | 6.44 | F | Multi-Racial | Latino | Healthy | Asthma, recurrent pneumonia |
| 17 | 0.18 | M | Unknown | Unknown | Premature (26wk), Bronchopulmonary dysplasia | Airway eval in setting of tracheostomy, home ventilation |
| 18 | 3.84 | M | Multi-Racial | Not Latino | Nemaline rod myopathy | Airway eval in setting of tracheostomy, home ventilation |
| 19 | 2.82 | M | White | Latino | Healthy | Chronic cough |
| 20 | 0.45 | F | Asian | Not Latino | Healthy | Unexplained baseline tachypnea |
| 21 | 3.38 | F | Asian | Not Latino | Vascular sling (repaired), tracheomalacia | Concern for chronic aspiration |
| 22 | 5.06 | M | Pacific Islander | Latino | Premature (29wk) | Asthma, obstructive sleep apnea |
| 23 | 7.31 | M | Multi-Racial | Not Latino | Premature (26wk), Bronchopulmonary dysplasia | Wheezing, vocal chord paresis |
| 24 | 2.02 | F | Black | Not Latino | Neonatal hypoxic ischemic encephalopathy | Airway eval in setting of tracheostomy, home ventilation |
| 25 | 5.74 | M | White | Not Latino | Healthy | Chronic cough |
| 26 | 1.97 | M | White | Not Latino | Primary ciliary dyskinesia | Chronic cough, snoring |
| 27 | 8.69 | F | Multi-Racial | Not Latino | Neuromuscular hypotonia | Obstructive sleep apnea, nocturnal hypoventilation |
| 28 | 2.57 | F | Multi-Racial | Latino | Healthy | Chronic cough, chronic wheeze |
| 29 | 4.07 | M | White | Not Latino | Healthy | Chronic cough, tracheomalacia |
| 30 | 12.89 | F | White | Not Latino | Healthy | Chronic cough, gastroesophageal reflux |
| 31 | 1.34 | F | Multi-Racial | Latino | Healthy | Chronic cough, recurrent pneumonia |
| 32 | 4.77 | F | White | Not Latino | Healthy | Concern for chronic aspiration |

**Legend:** All BAL samples were negative for infection by clinical microbiology diagnostics.

**Table S4. Clinical Characteristics of Enrolled Patients, Stratified by Trichotomized Color**

| Per-Patient Characteristics | Overall N = 253 | Clear BAL N = 192 | Light Red BAL  N = 36 | Dark Red BAL  N=25 | Sig. |
| --- | --- | --- | --- | --- | --- |
| Age (years) | 11.2 (4.8-17.1) | 11.5 (5.2-17.4) | 11.2 (4.4-16.0) | 8.5 (4.2-14.7) | p=0.302 |
| Sex |  |  |  |  | p=0.417 |
| Female | 102 (40%) | 73 (38%) | 17 (47%) | 12 (48%) |  |
| Male | 151 (60%) | 119 (62%) | 19 (53%) | 13 (52%) |  |
| Ethnicity |  |  |  |  | p=0.263 |
| Hispanic or Latino | 68 (27%) | 47 (24%) | 13 (36%) | 8 (32%) |  |
| Not Hispanic or Latino | 176 (70%) | 139 (72%) | 22 (61%) | 15 (60%) |  |
| Race |  |  |  |  | p=0.893 |
| Asian | 27 (11%) | 20 (10%) | 4 (11%) | 3 (12%) |  |
| Black | 29 (11%) | 22 (11%) | 2 (5.6%) | 5 (20%) |  |
| Multi-Racial | 36 (14%) | 28 (15%) | 5 (14%) | 3 (12%) |  |
| Native American | 3 (1.2%) | 3 (1.6%) | 0 (0%) | 0 (0%) |  |
| Pacific Islander | 2 (0.8%) | 2 (1.0%) | 0 (0%) | 0 (0%) |  |
| Unknown | 10 (4.0%) | 7 (3.6%) | 1 (2.8%) | 2 (8.0%) |  |
| White | 146 (58%) | 110 (57%) | 24 (67%) | 12 (48%) |  |
| Region |  |  |  |  | p=0.795 |
| USA/Atlantic | 27 (11%) | 21 (11%) | 4 (11%) | 2 (8.0%) |  |
| USA/Midwest | 34 (13%) | 24 (13%) | 6 (17%) | 4 (16%) |  |
| USA/Northeast | 20 (7.9%) | 15 (7.8%) | 4 (11%) | 1 (4.0%) |  |
| USA/South | 14 (5.5%) | 8 (4.2%) | 4 (11%) | 2 (8.0%) |  |
| USA/Southwest | 13 (5.1%) | 11 (5.7%) | 0 (0%) | 2 (8.0%) |  |
| USA/West | 117 (46%) | 89 (46%) | 15 (42%) | 13 (52%) |  |
| Australia | 23 (9.1%) | 20 (10%) | 2 (5.6%) | 1 (4.0%) |  |
| Canada | 5 (2.0%) | 4 (2.1%) | 1 (2.8%) | 0 (0%) |  |
| Disease |  |  |  |  | p=0.276 |
| Aplastic Anemia | 17 (6.7%) | 12 (6.3%) | 3 (8.3%) | 2 (8.0%) |  |
| Hemoglobinopathy | 11 (4.3%) | 9 (4.7%) | 0 (0%) | 2 (8.0%) |  |
| Histiocytic/HLH | 7 (2.8%) | 5 (2.6%) | 1 (2.8%) | 1 (4.0%) |  |
| Leukemia | 137 (54%) | 112 (58%) | 17 (47%) | 8 (32%) |  |
| Lymphoma | 12 (4.7%) | 8 (4.2%) | 3 (8.3%) | 1 (4.0%) |  |
| Metabolic | 12 (4.7%) | 7 (3.6%) | 3 (8.3%) | 2 (8.0%) |  |
| Multiple | 1 (0.4%) | 0 (0%) | 0 (0%) | 1 (4.0%) |  |
| Other | 5 (2.0%) | 3 (1.6%) | 1 (2.8%) | 1 (4.0%) |  |
| Primary immunodeficiency | 35 (14%) | 26 (14%) | 5 (14%) | 4 (16%) |  |
| Solid Tumor | 16 (6.3%) | 10 (5.2%) | 3 (8.3%) | 3 (12%) |  |
| HCT Type |  |  |  |  | p=0.319 |
| Allogeneic | 234 (92%) | 180 (94%) | 32 (89%) | 22 (88%) |  |
| Autologous | 19 (7.5%) | 12 (6.3%) | 4 (11%) | 3 (12%) |  |
| HCT Source |  |  |  |  | p=0.166 |
| Bone marrow | 97 (41%) | 77 (43%) | 12 (38%) | 8 (36%) |  |
| Cord blood | 33 (14%) | 21 (12%) | 9 (28%) | 3 (14%) |  |
| Peripheral blood | 104 (44%) | 82 (46%) | 11 (34%) | 11 (50%) |  |
| HCT Donor |  |  |  |  | p=0.426 |
| Matched related | 47 (20%) | 36 (20%) | 5 (16%) | 6 (27%) |  |
| Matched unrelated | 51 (22%) | 37 (21%) | 9 (28%) | 5 (23%) |  |
| Mismatched related | 70 (30%) | 56 (31%) | 6 (19%) | 8 (36%) |  |
| Mismatched unrelated | 65 (28%) | 50 (28%) | 12 (38%) | 3 (14%) |  |
| Conditioning Regimen* |  |  |  |  |  |
| Alkylating agent | 183 (72%) | 140 (73%) | 25 (69%) | 18 (72%) | p=0.912 |
| Anti-metabolite agent | 138 (55%) | 105 (55%) | 18 (50%) | 15 (60%) | p=0.740 |
| Serotherapy | 101 (40%) | 76 (40%) | 13 (36%) | 12 (48%) | p=0.635 |
| Total body irradiation | 75 (30%) | 57 (30%) | 12 (34%) | 6 (24%) | p=0.692 |

**Legend:** Count variables are listed as number with percentage. Continuous variables are listed as median with IQR. Ethnicity unknown for n=9. HCT Source and Donor type for allogeneic only. One donor type missing. *Conditioning agents: alkylating agents included busulfan, cyclophosphamide, melphalan, thiotepa, treosulfan. Anti-metabolite agents included clofarabine, cytarabine, fludarabine. Serotherapy agents included anti-thymocyte globulin (ATG) and alemtuzumab.

**Table S5. Characteristics for each BAL, Stratified by Trichotomized Color**

| Per-BAL Characteristics | Overall N = 322 | Clear BAL N = 240 | Light Red BAL N = 48 | Dark Red BAL  N = 34 | Sig. |
| --- | --- | --- | --- | --- | --- |
| Age at BAL (years) | 10.9 (4.8-16.9) | 11.1 (5.2-17.4) | 11.2 (3.7-16.7) | 7.4 (3.8-13.55) | p=0.061 |
| Time post-HCT (days) | 116 (36-352) | 143 (38-434) | 57 (29-183) | 82 (43-191) | p=0.013 |
| Days resp. symptoms to BAL | 8 (2-22) | 8 (3-24) | 9 (2-27) | 5 (2-16) | p=0.409 |
| Comorbidities |  |  |  |  |  |
| GVHD at time of BAL | 97 (33%) | 71 (32%) | 15 (36%) | 11 (41%) | p=0.582 |
| GVHD ever prior to BAL | 146 (50%) | 112 (50%) | 19 (45%) | 15 (56%) | p=0.703 |
| TMA prior to BAL | 30 (23%) | 9 (10%) | 8 (38%) | 13 (68%) | p<0.001 |
| Pre-BAL Respiratory Support |  |  |  |  | p<0.001 |
| No oxygen | 178 (55%) | 154 (64%) | 20 (42%) | 4 (12%) |  |
| Nasal oxygen or NIV | 82 (25%) | 53 (22%) | 13 (27%) | 16 (47%) |  |
| Mechanical ventilation | 62 (19%) | 33 (14%) | 15 (31%) | 14 (41%) |  |
| Blood Lab Values |  |  |  |  |  |
| WBC (10^6^/mL) | 4.40 (2.50-8.30) | 4.50 (2.50-8.40) | 4.20 (1.53-7.03) | 5.30 (3.10-8.20) | p=0.453 |
| ANC (10^6^/mL) | 3.04 (1.66-5.28) | 3.04 (1.66-5.20) | 2.82 (1.01-4.85) | 3.54 (2.09-6.99) | p=0.306 |
| ALC (10^6^/mL) | 0.41 (0.17-1.03) | 0.43 (0.18-1.13) | 0.37 (0.08-0.79) | 0.35 (0.21-0.70) | p=0.256 |
| BUN (mg/dL) | 15 (10-24) | 13 (9-20) | 20 (11-36) | 32 (16-42) | p<0.001 |
| eGFR (mL/min/1.73m^2^) | 110.1 (78.0-149.1) | 115.1 (83.5-151.7) | 93.8 (65.1-137.6) | 102.5 (46.1-145.8) | p=0.036 |
| BAL Lab Values |  |  |  |  |  |
| Red blood cells (x10^3^/uL) | 0.36 (0.05-1.90) | 0.16 (0.02-0.57) | 5.21 (2.33-14.1) | 67.5 (29.3-135) | p<0.001 |
| Total nucleated cells (x10^3^/uL) | 0.30 (0.14-1.13) | 0.29 (0.12-1.06) | 0.30 (0.14-0.51) | 0.43 (0.20-1.90) | p=0.397 |
| Neutrophils (cells/uL) | 49.3 (9.0-501) | 49.7 (7.5-500) | 40.6 (25.3-137.3) | 154.0 (27.2-576) | p=0.679 |
| Monos/Macrophages (cells/uL) | 135 (61.0-267) | 107 (49.5-265) | 132 (76.8-192) | 319 (88.9-850) | p=0.277 |
| Lymphocytes (cells/uL) | 13.5 (4.4-56.0) | 12.5 (3.5-48.5) | 13.8 (8.0-55.8) | 30.0 (11.1-81.7) | p=0.499 |
| Basophils (cells/uL) | 0.0 (0.0-0.0) | 0.0 (0.0-0.0) | 0.0 (0.0-2.7) | 0.0 (0.0-4.3) | p=0.848 |
| Eosinophils (cells/uL) | 0.0 (0.0-6.0) | 0.0 (0.0-7.4) | 0.0 (0.0-0.0) | 0.0 (0.0-0.0) | p=0.667 |
| BAL Microbiology Results |  |  |  |  |  |
| Any pathogen | 153 (48%) | 117 (49%) | 23 (48%) | 13 (38%) | p=0.516 |
| Bacteria | 73 (23%) | 63 (26%) | 5 (10%) | 5 (15%) | p=0.029 |
| Virus | 93 (29%) | 66 (28%) | 18 (38%) | 9 (26%) | p=0.358 |
| Eukaryote | 44 (14%) | 32 (13%) | 5 (10%) | 7 (21%) | p=0.398 |
| BAL Metagenomic Seq. |  |  |  |  |  |
| Any pathogen | 183 (58%) | 138 (59%) | 27 (56%) | 18 (55%) | p=0.837 |
| Bacteria | 109 (35%) | 89 (38%) | 13 (27%) | 7 (21%) | p=0.077 |
| Virus | 113 (36%) | 80 (34%) | 20 (42%) | 13 (39%) | p=0.573 |
| Eukaryote | 18 (5.7%) | 14 (6.0%) | 2 (4.2%) | 2 (6.1%) | p>0.999 |

**Legend:** Count variables are listed as number with percentage. Continuous variables are listed as median with IQR. GVHD unknown for n=28. TMA evaluable for UCSF subjects only (n=128). Metagenomic sequencing results unavailable for n=8.

**Table S6. Patient Outcomes, Stratified by Trichotomized Color**

| Per-Patient Outcomes | Overall N = 253 | Clear BAL N = 192 | Light Red BAL  N = 36 | Dark Red BAL  N=25 | Sig. |
| --- | --- | --- | --- | --- | --- |
| Need for Intensive Care | 135 (53%) | 85 (44%) | 27 (75%) | 23 (92%) | p<0.001 |
| Mechanical Ventilation ≥7 days | 58 (23%) | 31 (16%) | 12 (33%) | 15 (60%) | p<0.001 |
| In-Hospital Death | 52 (21%) | 27 (14%) | 14 (39%) | 11 (44%) | p<0.001 |
| Death or ≥7 days Ventilation | 79 (31%) | 44 (23%) | 17 (47%) | 18 (72%) | p<0.001 |

**Legend:** Count variables are listed as number with percentage. Continuous variables are listed as median with IQR.

**Table S7. Clinical Characteristics of TRANSPIRE Validation Cohort**

| Per-Patient Characteristics | Overall N = 53 | Clear BAL N = 45 | Blood-Tinged BAL N = 8 | Sig. |
| --- | --- | --- | --- | --- |
| Age (years) | 12.6 (8.7-16.5) | 13.9 (8.7-16.5) | 9.6 (3.9-14.1) | p=0.31 |
| Sex |  |  |  | p=0.70 |
| Female | 22 (42%) | 18 (40%) | 4 (50%) |  |
| Male | 31 (58%) | 27 (60%) | 4 (50%) |  |
| Race |  |  |  | p=0.73 |
| Asian | 1 (2%) | 1 (2%) | 0 (0%) |  |
| Black | 6 (11%) | 6 (13%) | 0 (0%) |  |
| Multi-Racial | 2 (4%) | 2 (4%) | 0 (0%) |  |
| Unknown | 2 (4%) | 1 (2%) | 1 (13%) |  |
| White | 42 (79%) | 35 (78%) | 7 (88%) |  |
| Disease |  |  |  | p=0.49 |
| Malignancy | 37 (70%) | 32 (71%) | 5 (63%) |  |
| Marrow failure | 6 (11%) | 4 (9%) | 2 (25%) |  |
| Immunodeficiency | 5 (9%) | 4 (9%) | 1 (13%) |  |
| Hemoglobinopathy | 4 (8%) | 4 (9%) | 0 (0%) |  |
| Genetic/Metabolic | 1 (2%) | 1 (2%) | 0 (0%) |  |
| HCT Type |  |  |  | — |
| Allogeneic | 53 (100%) | 45 (100%) | 8 (100%) |  |
| Autologous | 0 (0%) | 0 (0%) | 0 (0%) |  |
| HCT Source |  |  |  | p=0.25 |
| Bone marrow | 31 (58%) | 28 (62%) | 3 (38%) |  |
| Cord blood | 4 (8%) | 3 (7%) | 1 (13%) |  |
| Peripheral blood | 17 (32%) | 13 (29%) | 4 (50%) |  |
| HCT Donor |  |  |  | p=0.43 |
| Matched related | 11 (21%) | 8 (18%) | 3 (38%) |  |
| Matched unrelated | 20 (38%) | 18 (40%) | 2 (25%) |  |
| Mismatched related | 6 (11%) | 6 (13%) | 0 (0%) |  |
| Mismatched unrelated | 14 (26%) | 11 (24%) | 3 (38%) |  |
| Conditioning Regimen* |  |  |  |  |
| Alkylating agent | 51 (96%) | 43 (96%) | 8 (100%) | p=1.00 |
| Anti-metabolite agent | 19 (36%) | 14 (31%) | 5 (63%) | p=0.12 |
| Serotherapy | 18 (34%) | 13 (29%) | 5 (63%) | p=0.11 |
| Total body irradiation (TBI) | 12 (23%) | 10 (22%) | 2 (25%) | p=1.00 |
| Per-BAL Characteristics | **Overall**  **N= 65** | **Clear BAL N = 57** | **Blood-Tinged BAL N = 8** | **Sig.** |
| Time from HCT to BAL (days) | 175 (70-645) | 197 (85-751) | 60 (40-141) | p=0.013 |
| Respiratory Diagnosis  Infection   - *Viral* - *Bacterial* - *Fungal* - *Unclear*   BOS with infection  BOS without infection  IPS/DAH/Endothelial Injury | 26 (40%)   - 11 (17%) - 11 (17%) - 2 (3%) - 2 (3%)   12 (18%)  18 (28%)  9 (14%) | 22 (39%)   - 9 (16%) - 10 (18%) - 2 (4%) - 1 (2%)   12 (21%)  18 (32%)  5 (9%) | 4 (50%)   - 2 (25%) - 1 (13%) - 0 (0%) - 1 (13%)   0 (0%)  0 (0%)  4 (50%) | p=0.005 |
| Mortality 1-year post-BAL | 16 (25%) | 11 (19%) | 5 (63%) | p=0.018 |

**Legend:** Blood-tinged BAL color scoring includes red 2 (n=6), red 3 (n=1), red 5 (n=1). Continuous variables displayed as medians with IQR. Wilcoxon rank-sum test was used for continuous variables and Fisher’s exact test for categorical variables, excluding missing or unknown values. Conditioning agents were tested separately because categories are not mutually exclusive. Missing data include HCT source (n=1), HCT donor (n=2), and conditioning regimen (n=1).

**Table S8. Clinical Characteristics of the Utrecht Validation Cohort**

| Per-Patient Characteristics | Overall N = 32 | Clear BAL N = 26 | Blood-Tinged BAL N = 6 | Sig. |
| --- | --- | --- | --- | --- |
| Age (years) | 2.1 (0.8-12.3) | 1.8 (0.7-10.8) | 9.7 (4.0-14.7) | p=0.11 |
| Sex |  |  |  | p=1.00 |
| Female | 15 (47%) | 12 (46%) | 3 (50%) |  |
| Male | 17 (53%) | 14 (54%) | 3 (50%) |  |
| Race |  |  |  | p=0.29 |
| Caucasian | 22 (69%) | 19 (73%) | 3 (50%) |  |
| African/North African | 5 (16%) | 4 (15%) | 1 (17%) |  |
| Middle Eastern | 1 (3%) | 1 (4%) | 0 (0%) |  |
| Asian/SE Asian | 1 (3%) | 0 (0%) | 1 (17%) |  |
| Eastern European/Russian | 0 (0%) | 0 (0%) | 0 (0%) |  |
| Multiracial/Other | 0 (0%) | 0 (0%) | 0 (0%) |  |
| Unknown | 3 (9%) | 2 (8%) | 1 (17%) |  |
| Disease |  |  |  | p=0.92 |
| Malignancy | 12 (38%) | 10 (38%) | 2 (33%) |  |
| Inborn errors of immunity | 10 (31%) | 8 (31%) | 2 (33%) |  |
| Inborn errors of metabolism | 7 (22%) | 6 (23%) | 1 (17%) |  |
| Non-malignant hematologic | 3 (9%) | 2 (8%) | 1 (17%) |  |
| HCT Type |  |  |  | — |
| Allogeneic | 32 (100%) | 26 (100%) | 6 (100%) |  |
| Autologous | 0 (0%) | 0 (0%) | 0 (0%) |  |
| HCT Source |  |  |  | p=0.29 |
| Bone marrow | 7 (22%) | 5 (19%) | 2 (33%) |  |
| Cord blood | 23 (72%) | 20 (77%) | 3 (50%) |  |
| Peripheral blood | 2 (6%) | 1 (4%) | 1 (17%) |  |
| HCT Donor |  |  |  | p=0.29 |
| Matched related | 4 (12%) | 2 (8%) | 2 (33%) |  |
| Matched unrelated | 15 (47%) | 13 (50%) | 2 (33%) |  |
| Mismatched related | 0 (0%) | 0 (0%) | 0 (0%) |  |
| Mismatched unrelated | 13 (41%) | 11 (42%) | 2 (33%) |  |
| Conditioning Regimen* |  |  |  |  |
| Alkylating agent | 29 (91%) | 23 (88%) | 6 (100%) | p=1.00 |
| Anti-metabolite agent | 24 (75%) | 20 (77%) | 4 (67%) | p=0.62 |
| Total body irradiation (TBI) | 3 (9%) | 3 (12%) | 0 (0%) | p=1.00 |
| Per-BAL Characteristics | **Overall**  **N = 32** | **Clear BAL N = 26** | **Blood-Tinged BAL N = 6** | **Sig.** |
| Time from HCT to BAL (days) | 63 (21-105) | 63 (21-102) | 52 (21-99) | p=0.70 |
| Respiratory Diagnosis  Infection   - *Viral* - *Bacterial* - *Fungal*   IPS/DAH/Endothelial Injury | 9 (28%)   - 5 (16%) - 0 (0%) - 5 (16%)   23 (72%) | 6 (23%)   - 4 (15%) - 0 (0%) - 3 (12%)   20 (77%) | 3 (50%)   - 1 (17%) - 0 (0%) - 2 (33%)   3 (50%) | p=0.31 |
| Mortality 1-year post-BAL | 12 (38%) | 9 (35%) | 3 (50%) | p=0.65 |

**Legend:** Blood-tinged BAL color scoring includes red 1 (n=1), red 2 (n=2), red 3 (n=1), red 4 (n=1), and red 6 (n=1). Continuous variables displayed as medians with IQR. Wilcoxon rank-sum test was used for continuous variables and Fisher’s exact test for categorical variables, excluding missing or unknown values.

**Table S9. Cytokine Factor Analysis Across Derivation & Validation Cohorts**

|  | **Cytokine Factor 1** | **Cytokine Factor 2** | **Cytokine Factor 3** |
| --- | --- | --- | --- |
| **TRANSPIRE cohort** |  |  |  |
| Factor loading congruence between PTCTC & TRANSPIRE | 0.894 | 0.738 | 0.893 |
| Projected vs. de novo score correlation between PTCTC & TRANSPIRE | 0.929 (p<0.001) | 0.873 (p<0.001) | 0.964  (p<0.001) |
| Projected score correlation with BAL Hgb | 0.720 (p<0.001) | 0.357 (p=0.004) | 0.184 (p=0.148) |
| De novo score correlation with BAL Hgb | 0.663 (p<0.001) | 0.426 (p<0.001) | 0.199 (p=0.118) |
| **TRANSPIRE cohort** |  |  |  |
| Factor loading congruence between PTCTC & UTRECHT | 0.846 | 0.823 | 0.893 |
| Projected vs. de novo score correlation between PTCTC & UTRECHT | 0.926 (p<0.001) | 0.940 (p<0.001) | 0.959 (p<0.001) |
| Projected score correlation with BAL Hgb | 0.759 (p<0.001) | 0.523 (p=0.003) | 0.454 (p=0.010) |
| De novo score correlation with BAL Hgb | 0.680 (p<0.001) | 0.447 (p=0.012) | 0.440 (p=0.013) |

**Legend:** Loading congruence calculated as Tucker’s congruence coefficient. Correlations used Spearman’s rank-ordered correlation.
